# Comparative NMDA receptor modelling links *GRIN2C* to developmental and epileptic encephalopathy

**DOI:** 10.64898/2026.12.29.26371470

**Authors:** Haicui Wang, Paul Atigbire, Hannele Koillinen, Teddy Grand, Anna-Kaisa Anttonen, Mikko Muona, Anna-Elina Lehesjoki, Olga Nazarova, Özkan Özdemir, Cyril Mignot, Marco Tartaglia, Cordula Knopp, Boris Keren, Enrico Bertini, Pierre Paoletti, Sebahattin Cirak

**Affiliations:** Department of Pediatrics, Faculty of Medicine and University Hospital Cologne, University of Cologne, Cologne, Germany; Center for Molecular Medicine Cologne (CMMC), Faculty of Medicine, University of Cologne, Germany; Department of Human and Animal Cell Lines, Leibniz Institute DSMZ – German Collection of Microorganisms and Cell Cultures GmbH, Braunschweig, Germany; Division of Neuropaediatrics, Metabolics and Social Paediatrics, Department of Paediatrics and Adolescent Medicine, Ulm University Medical Center, Ulm University, Ulm, Germany; German Centre for Child and Adolescent Health (DZKJ), Partner Site Ulm, Ulm, Germany; Department of Clinical Genetics, Turku University Hospital, Turku, Finland; Institut de Biologie de l’École Normale Supérieure (IBENS), École Normale Supérieure, Université PSL, CNRS, INSERM, Paris, France; Division of Genetics and Clinical Pharmacology, HUS Diagnostic Center, Helsinki University Hospital, Helsinki, Finland; Department of Medical and Clinical Genetics, Medicum, University of Helsinki, Helsinki, Finland; Folkhälsan Research Center, Helsinki, Finland; Institute for Molecular Medicine Finland (FIMM), HiLIFE, University of Helsinki, Helsinki, Finland; Department of Genome Studies, Institute of Health Sciences, and Rare Diseases and Orphan Drugs Application and Research Center (ACURARE), Acıbadem Mehmet Ali Aydınlar University, Istanbul, Turkey; AP-HP, Hôpital de la Pitié-Salpêtrière, Département de Génétique, Sorbonne Université, Paris, France; AP-HP, Hôpital Armand-Trousseau, Centre de Référence Déficiences Intellectuelles de Causes Rares, Paris, France; Molecular Genetics and Functional Genomics Research Division, Bambino Gesù Children’s Hospital IRCCS, Rome, Italy; Center for Human Genetics and Genomic Medicine, Medical Faculty, RWTH Aachen University, Aachen, Germany; Laboratoire SeqOIA, Paris, France; Unit of Neuromuscular and Neurodegenerative Disorders, Laboratory of Molecular Medicine, Bambino Gesù Children’s Hospital IRCCS, Rome, Italy

**Keywords:** *GRIN2C*, GluN2C, NMDA receptor, M3 helix, pontocerebellar hypoplasia, developmental, epileptic encephalopathy

## Abstract

Missense variants in *GRIN1, GRIN2A, GRIN2B*, and *GRIN2D* cause severe neurodevelopmental disorders, whereas *GRIN2C* had not been established to cause a Mendelian disease. We asked whether comparative NMDA receptor modelling isolates *GRIN2C* variant pathogenicity and explains its rarity.

We modelled 122,645 missense substitutions across *GRIN1, GRIN2A, GRIN2B, GRIN2C*, and *GRIN2D* using four-gene leave-one-gene-out cross-validation, then scored 23,427 *GRIN2C* substitutions after excluding *GRIN2C* from training. Four *de novo GRIN2C* variants from unrelated patients underwent functional testing.

Across 1,637 reference variants, the area under the receiver operating characteristic curve reached 0.956 versus 0.931 for AlphaMissense, with the largest gain in *GRIN1* (0.952 versus 0.828). *GRIN2C* shows minimal fetal cortical expression before rising 17.3-fold in postnatal cerebellum. Despite gene-wide tolerance and reduced exon 13 coverage, the M3 and S1–M1 domains remain constrained. Among four tested variants, *de novo* p.Ala641Pro scored highest at 0.988, abolished a predicted M3 backbone hydrogen bond in structural models, and attenuated surface expression. In oocytes, it reduced currents (median 0.05 versus 0.70 µA), lowered agonist EC_50_ 2.0- to 2.5-fold, and accelerated MK-801 block 2.8-fold.

Our comparative atlas defines subunit-specific vulnerability and aids diagnosis of NMDA receptor disorders. We identified a disruptive *de novo GRIN2C* M3 variant causing pontocerebellar hypoplasia with developmental and epileptic encephalopathy.

## Introduction

N-methyl-D-aspartate receptors are heterotetrameric cation channels composed of two obligatory GluN1 subunits encoded by *GRIN1* and two GluN2 or GluN3 subunits.^1^ Each subunit comprises an amino-terminal domain, a bipartite ligand-binding domain (S1 and S2), transmembrane helices M1 to M4, and a C-terminal domain (Fig. 1A). Agonist binding opens the M3 SYTANLAAF gating collar, while extracellular Mg^2+^ blocks the M2 pore filter voltage-dependently.

**Figure 1.**
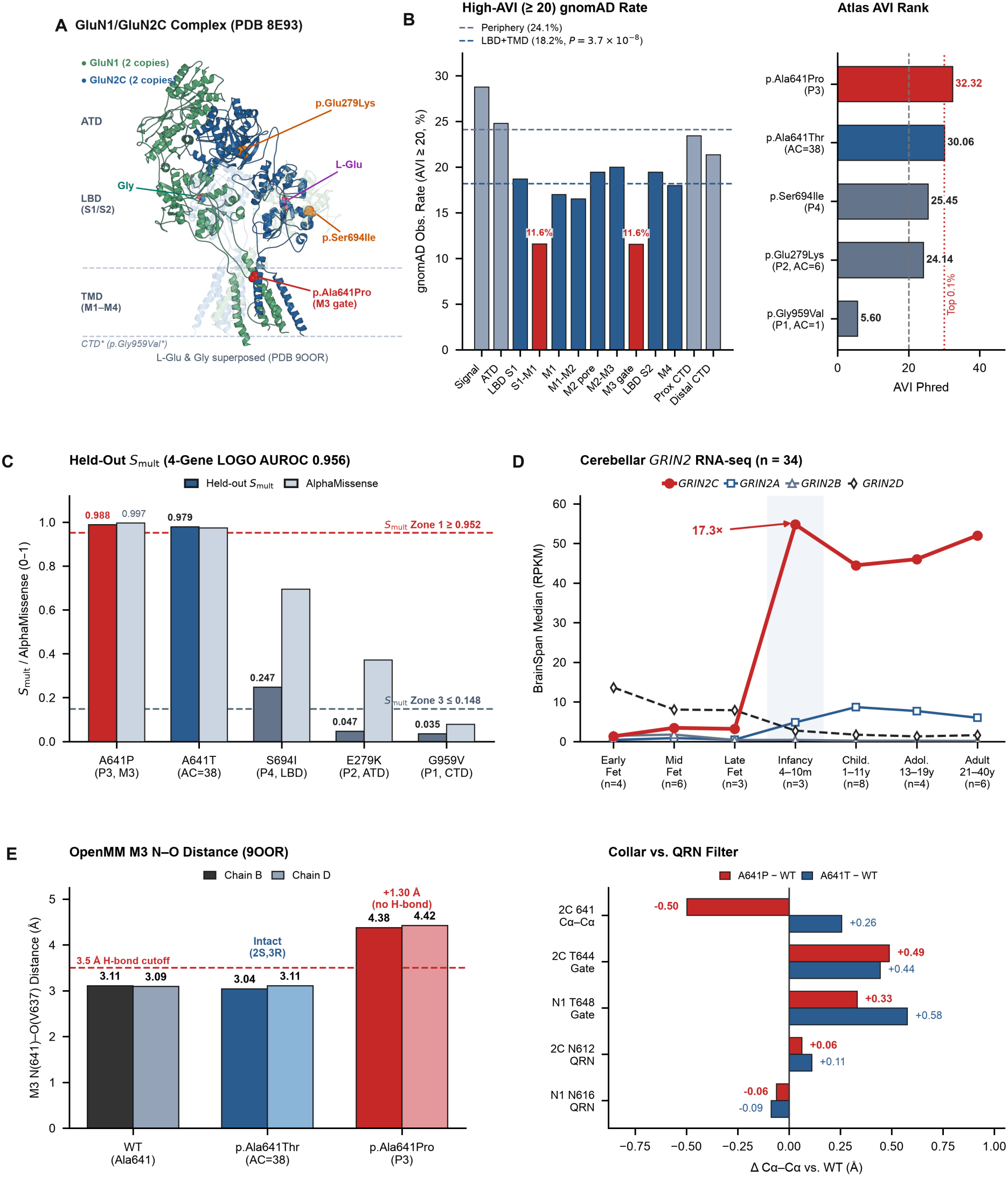
GluN1/GluN2C complex, genomic selection, five-gene pathogenicity atlas, cerebellar *GRIN2C* expression, and modelled M3 geometry. **(A)** Human GluN1/GluN2C heterotetramer cryo-EM overview (PDB 8E93; obligate GluN1 main subunit green, 2 copies; GluN2C steel blue, 2 copies) with superposed L-glutamate and glycine co-agonists (PDB 9OOR), indicating ATD, LBD (S1/S2), TMD (M1–M4; M3 gate), unresolved CTD (p.Gly959Val), and clinical variant positions. (**B**) High-AVI (≥ 20) gnomAD v4.1 observation rates across *GRIN2C* domains from 20,313 scored SNVs show depletion in M3 (14/121, 11.6%) and S1–M1 (13/112, 11.6%; left). Right: AVI Phred ranks for the four clinical variants and population variant p.Ala641Thr (AC = 38). (**C**) Held-out *S*_mult_ and AlphaMissense scores separating p.Ala641Pro (0.988; AlphaMissense 0.997) from the three clinical comparators while illustrating *S*_mult_ Zone 1 specificity limits at codon 641 (p.Ala641Thr, 0.979; dashed lines indicate *S*_mult_ thresholds ≥ 0.952 and ≤ 0.148; CADD v1.7 in Table 1). (**D**) BrainSpan human cerebellar *GRIN2* expression trajectory across 34 samples (per-stage *n* on x-axis) shows the 17.3-fold postnatal rise from late gestation (3.2 RPKM, *n* = 3) to infancy (54.8 RPKM, *n* = 3). Heterotetramer models and neocortical profiles appear in Supplementary Fig. S7; Supplementary Fig. S8. (**E**) Matched-start OpenMM minimisations on remodelled PDB 9OOR showing M3 N(641)–O(V637) distances consistent with hydrogen bonding in wild type (3.11/3.09 Å) and p.Ala641Thr (3.04/3.11 Å) versus loss of the amide donor and increased N–O separation in p.Ala641Pro (4.38/4.42 Å; left). Opposite-sign local GluN2C 641 Cα–Cα shifts (−0.50 vs. +0.26 Å) accompany overlapping upper-gate T644/T648 dilations and an intact M2 QRN selectivity filter (right). *Alt text:* Five-panel summary showing the human GluN1/GluN2C heterotetramer structure with domain organisation and clinical variant sites, reduced gnomAD observation of high-impact variants in M3 and S1–M1, high held-out model scores for both p.Ala641Pro and population variant p.Ala641Thr, a 17.3-fold rise in human cerebellar *GRIN2C* transcript abundance between late gestation and infancy, and longer modelled M3 N641–O637 backbone distance for proline than for threonine or wild type.

Heterozygous *de novo* missense variants in *GRIN1, GRIN2A, GRIN2B*, and *GRIN2D* cause developmental and epileptic encephalopathies shaped by subunit identity and domain position.^2–5^ Paediatric Mendelian causality in *GRIN2C* had not been established, as gnomAD v4.1 shows apparent global tolerance with pLI 0.00, LOEUF 1.01, and missense observed-to-expected ratio 1.04. Prior reports comprise three epilepsy families in a conference abstract carrying p.Asn70Lys, p.Met896Thr, and p.Thr906Arg^6^ and a C-terminal p.Ala1072Val allele in familial Alzheimer’s disease.^7^

Here we used comparative five-subunit modelling, exon coverage, and developmental transcriptomics to isolate *GRIN2C* missense vulnerability and explain its apparent rarity. We then assembled four *de novo GRIN2C* variants from a multicentre exome search and tested their effects on surface trafficking and channel function.

## Materials and methods

### Clinical cohorts and ethics

Four unrelated *de novo GRIN2C* carriers were ascertained independently across four collaborating centres before five-gene model development (Supplementary Methods S1.1). Written consent for phenotyping, genetic analysis, and publication of pseudonymised MRI and EEG was obtained under the Declaration of Helsinki. Institutional review boards approved the study in Cologne (no. 19-1269), Helsinki and Turku (no. HUS/2031/2020), Paris, and Rome. Variants mapped to GRCh38 and MANE Select NM_000835.6 (UniProt Q14957) were queried in gnomAD v4.1 and ClinVar through December 2026; MRIs were stripped of PACS identifiers and acquisition ages. Under medRxiv preprint privacy guidelines, patient ages, sex, ancestry, anthropometric values, pedigree indices, and detailed clinical histories have been pseudonymised or redacted. Full clinical details are available from the corresponding author upon reasonable request.

### Heterologous trafficking and *Xenopus* oocyte electrophysiology

Wild-type rat GluN1-1a and wild-type or variant rat GluN2C, where rat Gly952 corresponds to human Gly959, were co-expressed in HEK293T cells with N-terminally myc-tagged GluN2C and in *Xenopus laevis* oocytes with untagged constructs (Supplementary Methods S1.2). *Xenopus* procedures complied with EU Directive 2010/63/EU and French Law 2013-118 (#C75-05-31, #D75-05-31, #05137.02). Cell-surface biotinylation followed established HEK293T protocols,^8^ with Ponceau S staining and total-lysate anti-actin controls (Supplementary Fig. S1). Two-electrode voltage-clamp (TEVC) recordings at −60 mV in nominally Mg^2+^-free solution with 100 µM L-glutamate and glycine followed established protocols^9^ to measure maximal currents, agonist potency, and 200 nM (+)-MK-801 block.

### Genomic profiling, cross-subunit modelling, structure, and atlases

We profiled gnomAD v4.1 exon allele numbers, 103 AlphaGenome 2 *cis*-regulatory tracks, and AlphaGenome Atlas Variant Impact (AVI) Phred scores across 20,313 *GRIN2C* single-nucleotide variants (SNVs; Supplementary Methods S1.3).^10^ Because AVI incorporates gnomAD v4.1 allele frequencies during global training, regional selection tests compared domains within *GRIN2C* at matched AVI thresholds. Across 122,645 five-subunit substitutions, we trained the multiplicative model *S*_mult_ by four-fold leave-one-gene-out cross-validation (LOGO-CV) across *GRIN1, GRIN2A, GRIN2B*, and *GRIN2D* (Supplementary Methods S1.4).^11,12^ Paralog features were recomputed per fold excluding unaligned positions, and all 23,427 *GRIN2C* substitutions were scored held-out (Zone 1 ≥ 0.952; Zone 3 ≤ 0.148). OpenMM minimisations on PDB 9OOR^13^ and 8E93,^14^ expression atlases,^15,16^ and docking appear in Supplementary Methods S1.5–S1.7.

### Statistical analysis

Analytical units were variants or exons in genomic tests, individual oocytes in electrophysiology, and donors or tissue samples in BrainSpan. Oocyte endpoints are summarised as mean ± SD or median with interquartile range and compared by Kruskal-Wallis and Bonferroni-adjusted two-sided Mann-Whitney U tests across four contrasts against wild type. Genomic analyses used two-sided Mann-Whitney U, Fisher’s exact, and Spearman tests with bootstrap and Woolf 95% confidence bounds, alongside cryo-EM coverage stratification (Supplementary Methods S1.4).

## Results

### Five-gene atlas, selection, M3 modelling, and expression

Purifying selection in *GRIN2C* is sharply focused on its gating and ligand-binding core. Across all 11,097 unfiltered coding SNVs, gnomAD v4.1 observation rates were lower in the ligand-binding and transmembrane domains than in peripheral regions (21.0% versus 26.5%; odds ratio [OR] = 0.74, *P* = 4.0 × 10^−10^; Supplementary Fig. S2D). Restricting to high-impact sites (AVI ≥ 20) sharpened this gradient to 18.2% versus 24.1% (OR = 0.70, *P* = 3.7 × 10^−8^; Supplementary Fig. S2C). Depletion peaked in the 18-residue M3 core (residues 627–644) and the S1–M1 linker at 11.6% (Fig. 1B), matching pathogenic variant clustering across NMDA receptor gating and agonist-binding domains.^5,17^ Within our clinical series, AVI ranked p.Ala641Pro highest at 32.32 (top 0.06% genome-wide), ahead of same-codon population allele p.Ala641Thr at 30.06 (allele count 38; Supplementary Fig. S2).^10^

Combining cryo-EM geometry, conserved disulphides, and paralogous constraint improved variant discrimination across the receptor family. Across 1,637 reference variants in four-gene LOGO-CV, *S*_mult_ achieved an area under the receiver operating characteristic curve (AUROC) of 0.956 versus 0.931 for AlphaMissense (Supplementary Methods S1.4; Supplementary Fig. S3; Supplementary Fig. S4). Performance rose most sharply in *GRIN1* (0.952 versus 0.828), with a narrower gain across *GRIN2A, GRIN2B*, and *GRIN2D* (0.955 versus 0.951). Structural resolution defined the model’s operating boundary. At 1,172 resolved sites, *S*_mult_ reached 0.959 versus 0.912, whereas AlphaMissense led across 465 unresolved sites (0.847 versus 0.696, with zero Zone 1 calls; Supplementary Fig. S5). Zone 1 (≥ 0.952) delivered a positive likelihood ratio of 41.0 overall (one-sided 95% lower bound 27.5) and 25.6 across resolved sites (lower bound 17.2), meeting Pejaver et al. moderate pathogenic thresholds.^11^ In non-overlapping Epi25 cohorts, Zone 1 enrichment rose in developmental and epileptic encephalopathy (OR = 8.71, *P* = 0.061) compared with all epilepsies (OR = 1.03; Supplementary Fig. S4).

Applied held-out to *GRIN2C*, the atlas localised high-risk variation exclusively to the gating core. Overall, 12,686 five-subunit substitutions entered Zone 1, including 1,964 *GRIN2C* calls concentrated in extended M3 (71.4%) and S1–M1 (63.7%) across 153 residues, with none in the terminal domains (Supplementary Fig. S6). Within our clinical cohort, *S*_mult_ scored p.Ala641Pro highest at 0.988 (45th of 7,204 SNV-reachable *GRIN2C* variants; Fig. 1C, Table 1). All three clinical comparators and reported non-M3 alleles (p.Asn70Lys, p.Met896Thr, p.Thr906Arg,^6^ p.Ala1072Val^7^) remained in Zones 2 and 3. Yet structural scores alone lacked residue-level specificity at the M3 gate. Eighteen of 19 codon-641 substitutions entered Zone 1, including population alleles p.Ala641Thr (0.979; allele count [AC] = 38) and upper-gate p.Thr644Met (0.977; AC = 67), alongside Epi25 *GRIN2C* controls (Supplementary Methods S1.4).

**Table 1.**
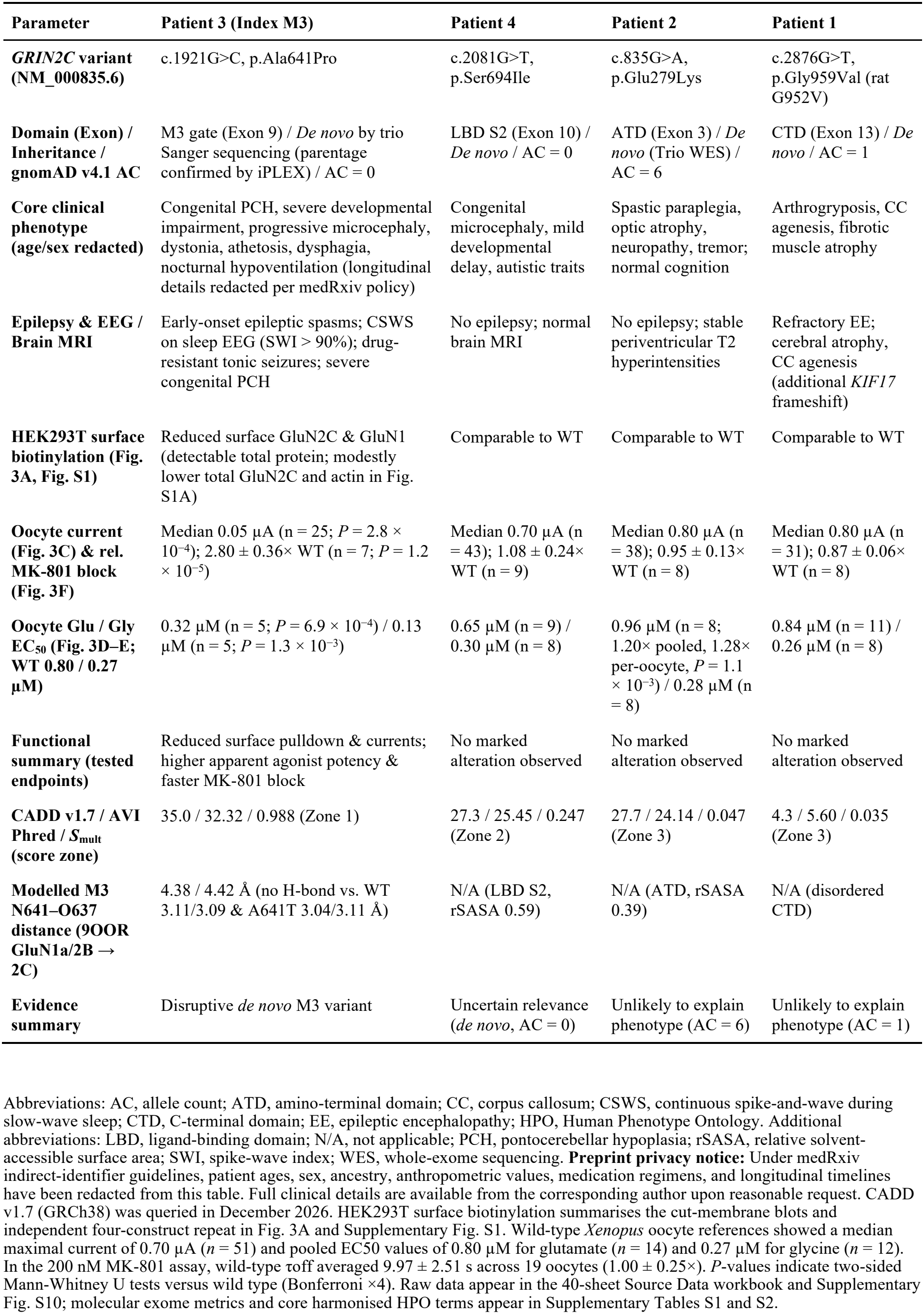
Clinical and functional findings in four carriers of *GRIN2C* variants.

| **Parameter** | **Patient 3 (Index M3)** | **Patient 4** | **Patient 2** | **Patient 1** |
|---|---|---|---|---|
| ***GRIN2C* variant (NM_000835.6)** | c.1921G>C, p.Ala641Pro | c.2081G>T, p.Ser694Ile | c.835G>A, p.Glu279Lys | c.2876G>T, p.Gly959Val (rat G952V) |
| **Domain (Exon) / Inheritance / gnomAD v4.1 AC** | M3 gate (Exon 9) / *De novo* by trio Sanger sequencing (parentage confirmed by iPLEX) / AC = 0 | LBD S2 (Exon 10) / *De novo* / AC = 0 | ATD (Exon 3) / *De novo* (Trio WES) / AC = 6 | CTD (Exon 13) / *De novo* / AC = 1 |
| **Core clinical phenotype (age/sex redacted)** | Congenital PCH, severe developmental impairment, progressive microcephaly, dystonia, athetosis, dysphagia, nocturnal hypoventilation (longitudinal details redacted per medRxiv policy) | Congenital microcephaly, mild developmental delay, autistic traits | Spastic paraplegia, optic atrophy, neuropathy, tremor; normal cognition | Arthrogryposis, CC agenesis, fibrotic muscle atrophy |
| **Epilepsy & EEG / Brain MRI** | Early-onset epileptic spasms; CSWS on sleep EEG (SWI > 90%); drug-resistant tonic seizures; severe congenital PCH | No epilepsy; normal brain MRI | No epilepsy; stable periventricular T2 hyperintensities | Refractory EE; cerebral atrophy, CC agenesis (additional *KIF17* frameshift) |
| **HEK293T surface biotinylation (Fig. 3A, Fig. S1)** | Reduced surface GluN2C & GluN1 (detectable total protein; modestly lower total GluN2C and actin in Fig. S1A) | Comparable to WT | Comparable to WT | Comparable to WT |
| **Oocyte current (Fig. 3C) & rel. MK-801 block (Fig. 3F)** | Median 0.05 µA (n = 25; *P* = 2.8 × 10<sup>−4</sup>); 2.80 ± 0.36× WT (n = 7; *P* = 1.2 × 10<sup>−5</sup>) | Median 0.70 µA (n = 43); 1.08 ± 0.24× WT (n = 9) | Median 0.80 µA (n = 38); 0.95 ± 0.13× WT (n = 8) | Median 0.80 µA (n = 31); 0.87 ± 0.06× WT (n = 8) |
| **Oocyte Glu / Gly EC<sub>50</sub> (Fig. 3D–E; WT 0.80 / 0.27 µM)** | 0.32 µM (n = 5; *P* = 6.9 × 10<sup>−4</sup>) / 0.13 µM (n = 5; *P* = 1.3 × 10<sup>−3</sup>) | 0.65 µM (n = 9) / 0.30 µM (n = 8) | 0.96 µM (n = 8; 1.20× pooled, 1.28× per-oocyte, *P* = 1.1 × 10<sup>−3</sup>) / 0.28 µM (n = 8) | 0.84 µM (n = 11) / 0.26 µM (n = 8) |
| **Functional summary (tested endpoints)** | Reduced surface pulldown & currents; higher apparent agonist potency & faster MK-801 block | No marked alteration observed | No marked alteration observed | No marked alteration observed |
| **CADD v1.7 / AVI Phred / *S*<sub>mult</sub> (score zone)** | 35.0 / 32.32 / 0.988 (Zone 1) | 27.3 / 25.45 / 0.247 (Zone 2) | 27.7 / 24.14 / 0.047 (Zone 3) | 4.3 / 5.60 / 0.035 (Zone 3) |
| **Modelled M3 N641–O637 distance (9OOR GluN1a/2B → 2C)** | 4.38 / 4.42 Å (no H-bond vs. WT 3.11/3.09 & A641T 3.04/3.11 Å) | N/A (LBD S2, rSASA 0.59) | N/A (ATD, rSASA 0.39) | N/A (disordered CTD) |
| **Evidence summary** | Disruptive *de novo* M3 variant | Uncertain relevance (*de novo*, AC = 0) | Unlikely to explain phenotype (AC = 6) | Unlikely to explain phenotype (AC = 1) |

Abbreviations: AC, allele count; ATD, amino-terminal domain; CC, corpus callosum; CSWS, continuous spike-and-wave during slow-wave sleep; CTD, C-terminal domain; EE, epileptic encephalopathy; HPO, Human Phenotype Ontology. Additional abbreviations: LBD, ligand-binding domain; N/A, not applicable; PCH, pontocerebellar hypoplasia; rSASA, relative solvent-accessible surface area; SWI, spike-wave index; WES, whole-exome sequencing. **Preprint privacy notice:** Under medRxiv indirect-identifier guidelines, patient ages, sex, ancestry, anthropometric values, medication regimens, and longitudinal timelines have been redacted from this table. Full clinical details are available from the corresponding author upon reasonable request. CADD v1.7 (GRCh38) was queried in December 2026. HEK293T surface biotinylation summarises the cut-membrane blots and independent four-construct repeat in Fig. 3A and Supplementary Fig. S1. Wild-type *Xenopus* oocyte references showed a median maximal current of 0.70 µA (*n* = 51) and pooled EC50 values of 0.80 µM for glutamate (*n* = 14) and 0.27 µM for glycine (*n* = 12). In the 200 nM MK-801 assay, wild-type τoff averaged 9.97 ± 2.51 s across 19 oocytes (1.00 ± 0.25×). *P*-values indicate two-sided Mann-Whitney U tests versus wild type (Bonferroni ×4). Raw data appear in the 40-sheet Source Data workbook and Supplementary Fig. S10; molecular exome metrics and core harmonised HPO terms appear in Supplementary Tables S1 and S2.

BrainSpan RNA-seq across 524 samples from 42 donors showed minimal early- and mid-fetal neocortical *GRIN2C* below 0.2 RPKM beside modest prenatal cerebellar levels of 1.3–3.4 RPKM (Fig. 1D; Supplementary Fig. S7; Supplementary Fig. S8). Between late gestation and infancy (three samples per stage), median cerebellar *GRIN2C* rose 17.3-fold to 54.8 RPKM, accounting for 87.3% of GluN2 transcripts. GTEx v8 confirmed 10.6-fold cerebellar enrichment over cortex. Human Protein Atlas v24 single-nucleus profiles derived from the adult human brain atlas^16^ localised neuronal *GRIN2C* to cerebellar granule cells, pontine neurons, and medial ganglionic eminence interneurons alongside cortical astrocytes. This distribution extends prior subunit syntheses^15^ and mirrors postnatal induction in rodents.^18^

Because closed-pore human PDB 8E93^14^ lacks an open gate, matched-start OpenMM minimisations on GluN2C-remodelled open-state PDB 9OOR^13^ compared wild type, p.Ala641Pro, and p.Ala641Thr (Fig. 1E, Supplementary Methods S1.6). Pro641 lacks the backbone amide hydrogen required to donate the helical hydrogen bond to Val637. In the relaxed model, the M3 N641–O637 distance increased by 1.30 Å to 4.38–4.42 Å, whereas wild type and p.Ala641Thr preserved 3.04–3.11 Å bonding (Table 1). Local GluN2C 641 Cα–Cα spacing shifted oppositely for p.Ala641Pro (−0.50 Å) and p.Ala641Thr (+0.26 Å), upper-gate dilations overlapped across both variants, and the M2 selectivity filter stayed intact.

### Exon 13 coverage and four *GRIN2C* carriers

Multicentre exome sequencing identified four unrelated heterozygous *GRIN2C* carriers harbouring p.Glu279Lys, p.Ala641Pro, p.Ser694Ile, and p.Gly959Val (Table 1, Fig. 2A–B). Across 807,162 gnomAD v4.1 exomes and genomes, exons 2–12 maintained uniform median exome allele numbers near 1.46 million, while GC-rich exon 13 dropped 64.5% to 519,315 (Supplementary Methods S1.3). *GRIN2C* carried 253 canonical loss-of-function variants across 804 alleles, with zero loss-of-function or transmembrane homozygotes and zero helical M3 prolines across residues 627–654. In gnomAD v4.1, p.Glu279Lys occurred six times and p.Gly959Val once, while p.Ala641Pro and p.Ser694Ile were absent; GeneMatcher identified no second rare *de novo* transmembrane proband.

**Figure 2.**
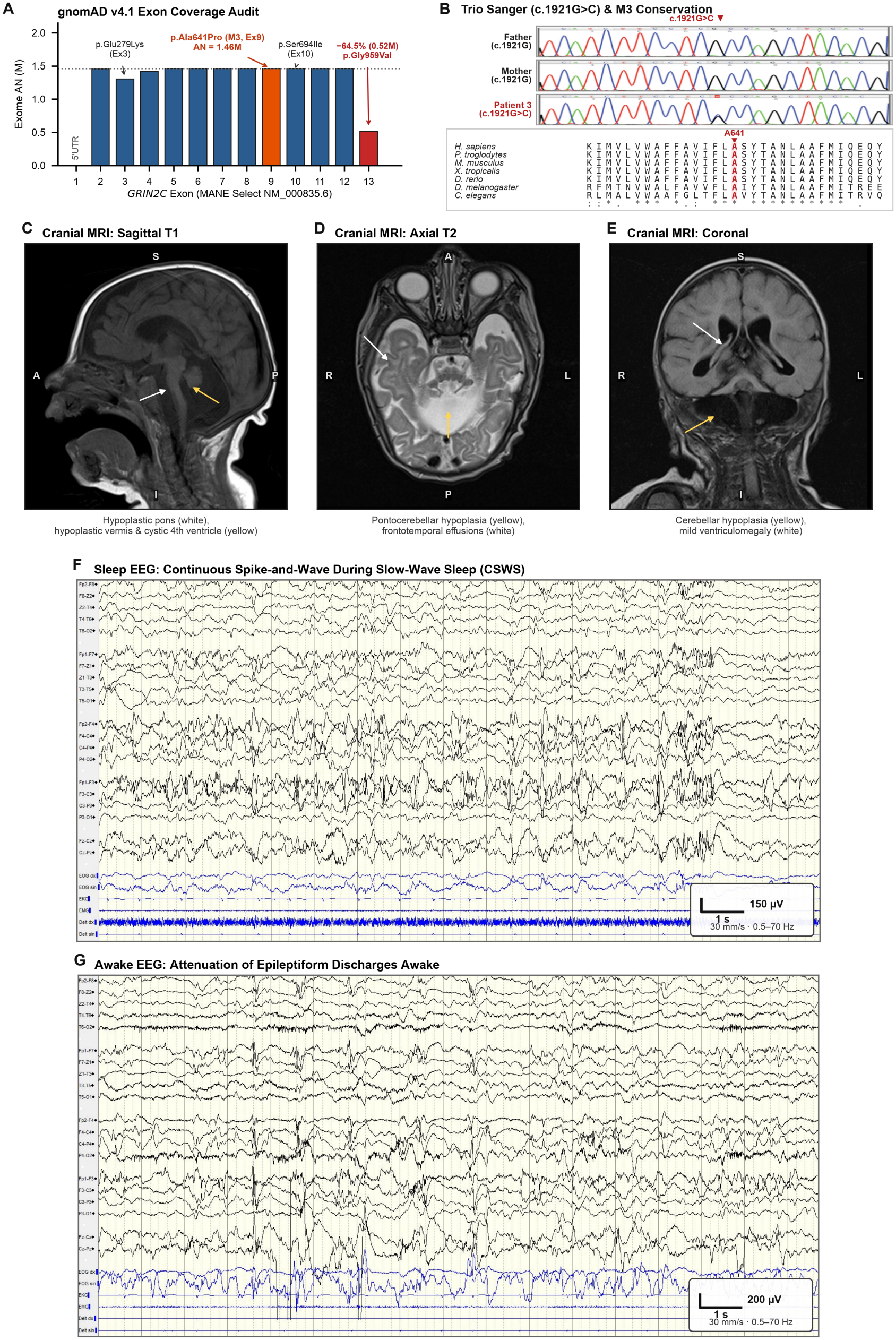
*GRIN2C* gnomAD v4.1 exon-coverage audit, trio genetics, cranial MRI, and sleep versus awake EEG in Patient 3. (A) Median evaluable exome allele number (AN) across all 13 exons of *GRIN2C* (NM_000835.6) in gnomAD v4.1 (807,162 exomes and genomes). Coverage is uniform across Exons 2–12 (Exon 9 median AN = 1.46M, p.Ala641Pro) but drops 64.5% in GC-rich Exon 13 (0.52M, residues 862–1,233, p.Gly959Val). (B) Trio Sanger chromatograms confirming *de novo* c.1921G>C (p.Ala641Pro; parentage verified by Agena iPLEX Pro) and cross-species conservation of Ala641. (C–E) Identifier-free early postnatal cranial MRI (sagittal T1, axial T2, and coronal MRI). Arrows indicate hypoplastic pons (white, C), upwardly rotated hypoplastic vermis with cystic fourth ventricle (yellow, C–D), bilateral frontotemporal subdural effusions (white, D), cerebellar hemisphere hypoplasia (yellow, E), and mild lateral ventriculomegaly (white, E). (F–G) Sleep EEG showing CSWS (SWI > 90%, 150 µV/cm) and awake comparison EEG (200 µV/cm; longitudinal bipolar 10–20 montage), with pixel-calibrated 1 s (30 mm) and 1 cm (150 µV / 200 µV) scale bars. **Preprint privacy note:** Acquisition ages have been omitted from panels C–G and this legend in compliance with medRxiv preprint privacy guidelines; full clinical details are available from the corresponding author upon reasonable request. Alt text: Exon coverage bar chart of GRIN2C in gnomAD v4.1 showing reduced Exon 13 median exome allele number, trio Sanger chromatograms confirming de novo p.Ala641Pro absent in both parents with cross-species conservation, cranial MRI panels showing a small pons and cerebellum with an enlarged fourth ventricle, and EEG panels showing prominent spike-wave discharges during sleep that attenuate during wakefulness.

Patient 3 carried *de novo* c.1921G>C, p.Ala641Pro, with congenital pontocerebellar hypoplasia and developmental and epileptic encephalopathy (Table 1, Fig. 2B–G). Early postnatal cranial MRI showed severe pontocerebellar hypoplasia, a thin brainstem, and an upwardly rotated hypoplastic vermis with cystic fourth-ventricle enlargement, accompanied by mild ventriculomegaly and bilateral frontotemporal subdural effusions (Supplementary Table S1).

The clinical course featured early-onset epileptic spasms evolving into drug-resistant developmental and epileptic encephalopathy with continuous spike-and-wave during slow-wave sleep (CSWS). Sleep EEG showed a clinical non-REM spike-wave index (SWI) above 90% at 150 µV/cm versus attenuated awake discharges at 200 µV/cm (Fig. 2F–G). Additional features included severe global neurodevelopmental impairment, progressive microcephaly, dystonia, athetosis, dysphagia requiring gastrostomy feeding, and nocturnal hypoventilation requiring non-invasive respiratory support. Exome sequencing identified no explanatory coding variant in assessed encephalopathy or pontocerebellar hypoplasia genes, with chromosomal microarray and genome sequencing unavailable (Supplementary Table S1). Trio Sanger sequencing confirmed *de novo* p.Ala641Pro, and Agena iPLEX Pro confirmed parentage (Fig. 2B). Under medRxiv privacy guidelines, individual ages, sex, ancestry, anthropometric measurements, medication regimens, and longitudinal timelines have been redacted here. Full clinical data are available from the corresponding author upon reasonable request.

The three comparator carriers had distinct clinical presentations without pontocerebellar hypoplasia (Table 1, Supplementary Table S1). Patient 1 carried *de novo* p.Gly959Val with arthrogryposis, epileptic encephalopathy, corpus callosum agenesis, fibrotic muscle atrophy, and a *KIF17* frameshift p.Pro991Thrfs*6 in an unestablished OMIM gene. Patient 2 carried *de novo* p.Glu279Lys with spastic paraplegia, optic atrophy, neuropathy, tremor, and normal cognition. Patient 4 carried *de novo* p.Ser694Ile with congenital microcephaly, mild developmental delay, and autistic traits without epilepsy.

### p.Ala641Pro enhances gating but reduces surface abundance

Functional assays in HEK293T cells and *Xenopus* oocytes confirmed that only p.Ala641Pro disrupted the receptor (Table 1, Fig. 3A–B). In HEK293T total lysates, GluN2C-myc and co-expressed GluN1 remained detectable across all four variants (Supplementary Fig. S1A). On both cell-surface biotinylation membranes, however, surface GluN2C and co-assembled GluN1 signals were selectively attenuated only for p.Ala641Pro (Supplementary Fig. S1B–C).

**Figure 3.**
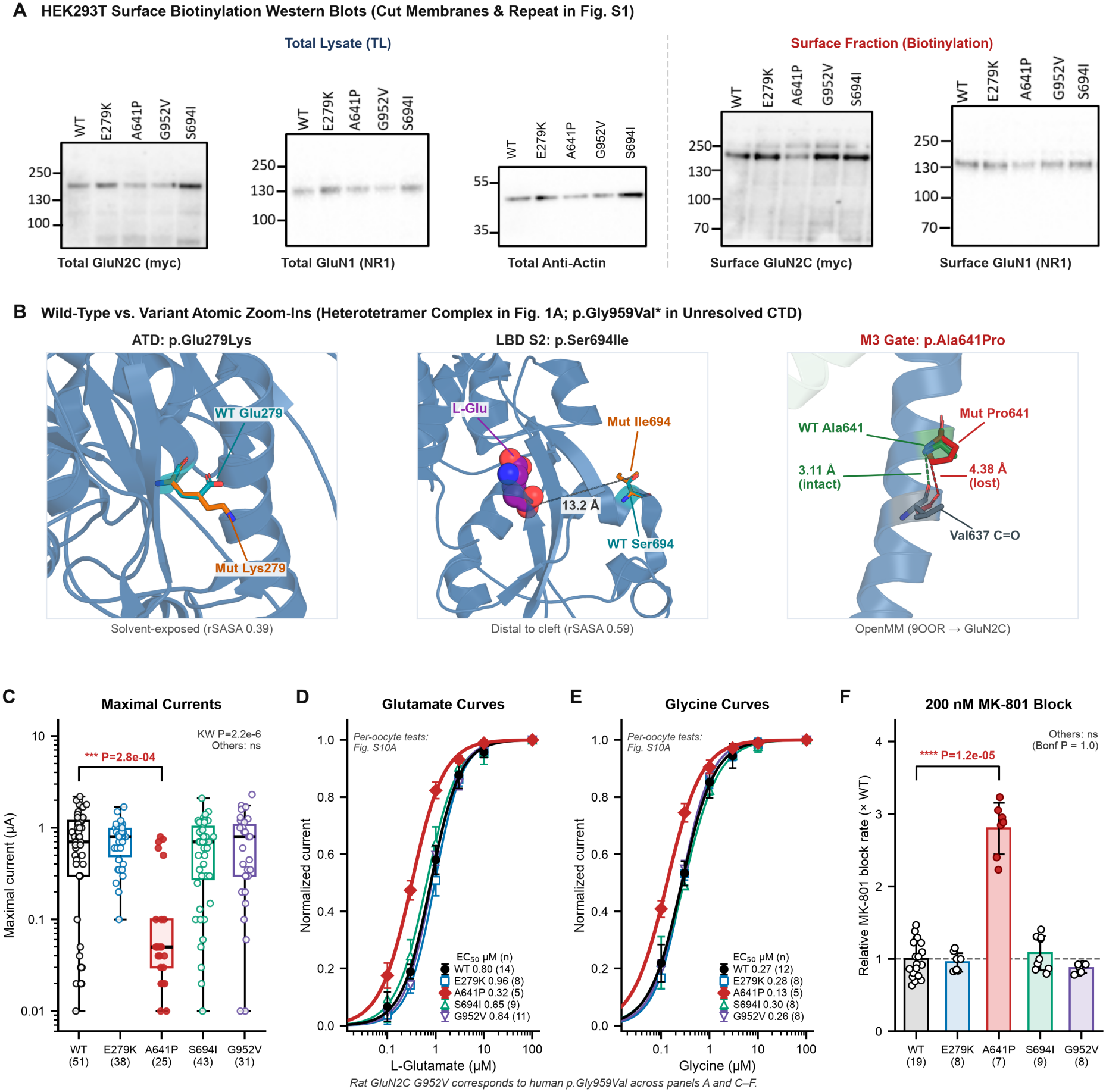
Functional characterisation of four clinical *GRIN2C* variants in HEK293T cells and *Xenopus* oocytes. **(A)** HEK293T total and cell-surface biotinylation immunoblots from cells co-expressing wild-type rat GluN1 and N-terminally myc-tagged wild-type or variant rat GluN2C (rat G952V equals human p.Gly959Val), probed for GluN2C, GluN1, and actin (250–35 kDa). Anti-actin served as the loading control on the total-lysate membrane (55–35 kDa), and the surface-biotinylated NeutrAvidin fraction (250–70 kDa) was probed for GluN2C (myc) and co-assembled GluN1. Panel A retains the original gel loading order without lane splicing (WT, E279K, A641P, G952V, S694I). Full cut membranes, Ponceau S scans, and a four-construct repeat appear in Supplementary Fig. S1. (**B**) Wild-type versus mutant atomic zoom-in views referenced to the Fig. 1A human GluN1a/GluN2C cryo-EM heterotetramer (PDB 8E93; superposed L-glutamate [magenta] and glycine [teal] co-agonists from PDB 9OOR, LBD Cα RMSD 0.89–0.96 Å; p.Gly959Val lies in the unresolved CTD): ATD p.Glu279Lys, LBD S2 p.Ser694Ile (13.2 Å from L-glutamate), and OpenMM-relaxed M3 p.Ala641Pro showing increased N641–O637 distance upon loss of the backbone amide hydrogen (3.11 Å vs. 4.38 Å). (**C–F**) Two-electrode voltage-clamp recordings of diheteromeric receptors composed of wild-type rat GluN1 and untagged wild-type or variant rat GluN2C expressed in *Xenopus* oocytes (100 µM glutamate/glycine, −60 mV, nominally Mg^2+^-free; two wild-type or two variant GluN2C subunits), plotted in ascending amino-acid order (WT, E279K, A641P, S694I, G952V = human p.Gly959Val). (**C**) Maximal currents in expressing oocytes (*n* = 25–51/construct; box = interquartile range, centre line = median, whiskers = 1.5× IQR, circles = individual oocytes), showing reduced median amplitude for p.Ala641Pro (0.05 vs. 0.70 µA, Bonferroni *P* = 2.8 × 10^−4^) with five 0.50–0.80 µA outliers. (**D–E**) Normalised glutamate (*n* = 5–14) and glycine (*n* = 5–12) concentration-response curves (mean ± SD; pooled Hill fits; per-oocyte EC_50_ tests in Supplementary Fig. S10A) showing leftward shifts for p.Ala641Pro (0.32 vs. 0.80 µM glutamate; 0.13 vs. 0.27 µM glycine). (**F**) Relative 200 nM MK-801 block rates normalised to wild-type mean 1/τ_off_ (mean ± SD with individual oocytes, *n* = 7–19), showing 2.80 ± 0.36× faster block for p.Ala641Pro (Bonferroni *P* = 1.2 × 10^−5^) versus 0.87×–1.08× for comparators (Series 4 vs. 5 breakdown in Supplementary Fig. S10B). *Alt text:* Five-lane HEK293T total lysate and surface biotinylation Western blot panels showing reduced surface GluN2C and GluN1 for p.Ala641Pro with detectable total protein and actin, structural zoom-ins referenced to the human GluN1/GluN2C complex with superposed co-agonists for p.Glu279Lys, p.Ser694Ile, and p.Ala641Pro, and *Xenopus* oocyte recordings in ascending amino-acid order showing markedly reduced median agonist-evoked currents, leftward-shifted glutamate and glycine curves, and 2.8-fold faster relative MK-801 block for p.Ala641Pro.

In *Xenopus* oocytes expressing diheteromeric receptors with two variant GluN2C subunits, all three comparators matched wild-type maximal currents at medians of 0.70–0.80 versus 0.70 µA (Kruskal-Wallis *P* = 2.2 × 10^−6^; Fig. 3C, Table 1). Variant p.Ala641Pro reduced median current fourteenfold to 0.05 µA across 25 oocytes (*P* = 2.8 × 10^−4^), alongside five oocytes retaining 0.50–0.80 µA. We next tested agonist potency and channel gating using concentration-response curves and established MK-801 kinetic assays^9,19^ adapted to 200 nM for low-open-probability GluN2C. Comparator EC_50_ values stayed within 1.5-fold of wild type, with only a small glutamate shift for p.Glu279Lys (1.20-fold pooled, 1.28-fold per oocyte, *P* = 1.1 × 10^−3^). In contrast, p.Ala641Pro lowered glutamate EC_50_ to 0.32 versus 0.80 µM (*P* = 6.9 × 10^−4^) and glycine EC_50_ to 0.13 versus 0.27 µM (*P* = 1.3 × 10^−3^). This 2.0- to 2.5-fold potency gain held across protocol-matched series (Fig. 3D–E; Supplementary Methods S1.2). Relative MK-801 block matched wild type for comparators (0.87×–1.08×) but rose to 2.80 ± 0.36× for p.Ala641Pro across seven oocytes (*P* = 1.2 × 10^−5^; Fig. 3F). This acceleration persisted across independent batches (2.63× in Series 4 and 2.99× in Series 5; Supplementary Fig. S10). Because both wild-type and mutant receptors saturate near 100 µM of each agonist, faster MK-801 block paired with lower agonist EC_50_ points to enhanced gating. Given GluN2C’s low intrinsic open probability near 0.01 versus 0.5 for GluN2A,^19^ p.Ala641Pro combines elevated channel gating with impaired surface delivery.

## Discussion

Identifying a parentage-confirmed *de novo* M3 variant in *GRIN2C* that pairs severe surface depletion with enhanced channel gating addresses a long-standing gap in the NMDA receptor gene family. Across four unrelated carriers tested functionally, only p.Ala641Pro disrupted receptor assembly and kinetics, showing that this *de novo* M3 variant causes congenital pontocerebellar hypoplasia with developmental and epileptic encephalopathy in Patient 3.

In *GRIN1, de novo* M3 and S2 variants elevating agonist potency cause bilateral polymicrogyria, postnatal microcephaly, and intractable epilepsy,^20^ linking altered NMDA receptor gating to brain malformation and epileptogenesis. Among our four carriers, M3 gate location, absence from gnomAD v4.1, and selective receptor disruption converge exclusively on Patient 3. Three epilepsy families with non-M3 *GRIN2C* variants were outlined in a conference abstract,^6^ involving Zone 3 p.Asn70Lys and uncalibrated C-terminal alleles p.Met896Thr and p.Thr906Arg; independent M3 recurrences will define the broader spectrum. Variant p.Ser694Ile remained wild-type-like and retains uncertain clinical relevance. Both p.Glu279Lys and wild-type-like p.Gly959Val, found alongside a *KIF17* frameshift, are unlikely to explain their phenotypes.

Comparative five-gene modelling improves on sequence-only predictors by combining cryo-EM geometry, conserved disulphides, and paralogous constraint, yielding its strongest gain in *GRIN1*. Earlier surveys reported M3 selection in *GRIN1, GRIN2A, GRIN2B*, and *GRIN2D* alongside apparent tolerance in *GRIN2C*.^21^ Our coverage and developmental profiles reconcile those observations. Heterozygous loss-of-function tolerance matching viable *Grin2c* knockout mice,^22^ reduced exon 13 coverage also noted around p.Ala1072Val,^7^ sparse early cortical transcription, and postnatal cerebellar upregulation coexist with focal M3 and S1–M1 selection. Within that architecture, the atlas separates the adult C-terminal Alzheimer’s allele p.Ala1072Val, which elevates surface expression and currents,^7^ from our *de novo* M3 substitution, while local minimisation distinguishes proline backbone disruption from population allele p.Ala641Thr. Because Zone 1 meets Pejaver moderate pathogenic evidence across resolved *GRIN1, GRIN2A, GRIN2B*, and *GRIN2D* domains and pinpoints *GRIN2C* gating vulnerability, this atlas directly aids diagnosis of NMDA receptor disorders.

Pairing smaller macroscopic currents with higher agonist potency and faster MK-801 block reflects a conserved M3 gating mechanism. Destabilising the closed-state M3 activation gate^21^ lowers the opening barrier and can allosterically raise apparent agonist potency through efficacy-coupled gating shifts.^15^ Across 48 M3 variants in *GRIN1, GRIN2A*, and *GRIN2B*, enhanced gating predominates, yet homologous *GRIN2A* p.Ala643Asp and nearby *GRIN2B* p.Ala636Pro or *GRIN1* p.Tyr647Cys similarly impair trafficking.^21^ *GRIN2D* M3 variants p.Ala675Thr and p.Ala678Asp similarly reduce macroscopic currents yet raise agonist potency; both alleles lowered memantine potency 2.3- to 4.4-fold, and p.Ala678Asp drove neuronal excitotoxicity through higher open probability.^23^ Fewer channels diminish total current, whereas higher open probability increases charge transfer per surface receptor if wild-type subunits rescue assembly. Because heterozygous *GRIN2C* loss of function is tolerated in the general population, a pathogenic loss-of-function mechanism would require dominant-negative interference with co-assembled subunits. Because diheteromeric and triheteromeric receptors can diverge across *GRIN* variants^9,24^ and differ in native stoichiometry,^25^ heterozygous human recordings under physiological Mg^2+^ must establish net signalling direction.

In a clinical memantine cohort, pore-proximal M3 gain-of-function variants including *GRIN2B* p.Leu643Pro showed reduced memantine sensitivity and frequent treatment failure or seizure worsening.^26^ Direct blocker concentration-response testing must therefore accompany heterozygous recordings before evaluating open-channel blockers such as memantine or dextrorphan, or the GluN2C/2D-selective negative allosteric modulator NAB-14.^27^ If dominant-negative loss of function predominates, glycine-site options include the GluN2C-preferring super-agonists D-cycloserine^28^ and AICP,^29^ or the D-serine precursor L-serine evaluated in non-*GRIN2C* trials.^30^

Independent recurrence in additional unrelated individuals carrying disruptive *GRIN2C* M3 variants will define the full phenotypic spectrum, and Zone 1 predictions apply specifically to structurally resolved domains. Trafficking relied on qualitative HEK293T biotinylation, with a single total-lysate blot showing mildly lower p.Ala641Pro and anti-actin loading (Supplementary Fig. S1A). Electrophysiology used diheteromeric rat receptors in nominally Mg^2+^-free solution, where p.Ala641Pro currents varied across recording batches (Series 4, 5, 7, and 8; Supplementary Methods S1.2). Quantitative surface assays, heterozygous human recordings under physiological Mg^2+^, and electrophysiology of p.Ala641Thr are priority next steps. Because Pro641 sits near the MK-801 vestibule, altered blocker access could contribute alongside concordant potency shifts; single-channel and pulse-chase assays can dissect conductance, open probability, and stability. Because congenital pontocerebellar hypoplasia precedes the postnatal cerebellar surge, fetal rhombic-lip profiling is warranted to assess focal progenitor expression diluted in bulk RNA-seq. Finally, rigid modelling lacked explicit membranes and failed open-pore blocker redocking (Supplementary Table S3; Supplementary Fig. S9), motivating open-state human GluN1/GluN2C cryo-EM structures and explicit-membrane simulations.

## Supporting information

Supplementary Source Data Workbook (40 Sheets)

## Data Availability

All primary experimental data, per-variant leave-one-gene-out predictions (1,637 reference variants), and single-oocyte electrophysiological datasets are provided in the accompanying 40-sheet Source Data workbook and Supplementary Material. To comply with medRxiv preprint privacy guidelines, individual patient ages, sex, ancestry, anthropometric values, medication regimens, and detailed longitudinal clinical histories have been redacted from this preprint; full clinical details are available to qualified researchers from the corresponding author upon reasonable request. Upon peer-reviewed publication, the complete five-gene saturation atlas (122,645 substitutions) and reproducible analysis scripts will be deposited publicly on Zenodo and GitHub. Individual patient exome sequencing files are restricted by institutional ethics approvals and cannot be shared publicly.

## Author contributions

Conceptualization: H.W., P.P., S.C. Clinical phenotyping, neuroimaging, EEG, and exome sequencing: H.K., A.-K.A., M.M., A.-E.L., O.N., C.M., M.T., C.K., B.K., E.B., S.C. Exome bioinformatics and variant filtering: Ö.Ö., M.M., S.C. Heterologous expression in HEK293T trafficking assays: H.W. *Xenopus* oocyte electrophysiology: T.G. Genomic auditing, cross-subunit modelling, structural relaxation, and expression atlas integration: P.A., S.C. Writing (original draft): H.W., P.A., S.C. Writing (review and editing): all authors. Supervision: A.-E.L., P.P., S.C. All authors read and approved the final manuscript.

## Data and code availability

Primary data, per-variant LOGO-CV out-of-fold predictions, and single-oocyte TEVC datasets are provided in the accompanying 40-sheet Source Data workbook (Supplementary Table S4; GRIN2C_All_Primary_Data_Tables_40Sheets.xlsx). The complete five-gene (122,645 substitutions) and held-out *GRIN2C* (23,427 substitutions) Saturation Atlas and portable Reproducibility Code Archive will be deposited openly on Zenodo and GitHub upon peer-reviewed publication. Both archives are available immediately upon reasonable request for editorial and peer review. Original full-height cut-membrane immunoblots, Ponceau S scans, and the independent repeat appear in Supplementary Fig. S1. Additional experimental data are available upon reasonable request; patient exome files are restricted by institutional ethics approvals.

## Acknowledgements

We thank the four families, referring clinicians, and Nur Kocaturk, Hülya-Sevcan Daimagüler, Matthias Pergande, and Rosanne Sprute for technical assistance with the laboratory work. A.-K.A. is a member of the European Reference Network on Rare Congenital Malformations and Rare Intellectual Disability (ERN-ITHACA) and the European Reference Network for Rare and Complex Epilepsies (ERN EpiCARE). During manuscript revision, Google Antigravity (Gemini) assisted under author supervision with language polishing, formatting, and verification scripts whose outputs were audited directly by the authors against primary source data; no experimental or clinical images were created or altered by AI, and all scientific interpretations, data curation, and clinical assessments remain the full responsibility of the authors.

## Supplementary material

Supplementary material accompanies this medRxiv preprint (Supplementary Methods S1.1–S1.7, Supplementary Tables S1–S4, Supplementary Figs. S1–S10, and the 40-sheet Source Data workbook). The 122,645-variant Saturation Atlas and Reproducibility Code Archive will be deposited openly on Zenodo and GitHub upon peer-reviewed publication.

## References

1. Paoletti P, Bellone C, Zhou Q. NMDA receptor subunit diversity: impact on receptor properties, synaptic plasticity and disease. Nat Rev Neurosci. 2013;14(6):383–400.

2. Li D, Yuan H, Ortiz-Gonzalez XR, et al. GRIN2D recurrent de novo dominant mutation causes a severe epileptic encephalopathy treatable with NMDA receptor channel blockers. Am J Hum Genet. 2016;99(4):802–816.

3. Platzer K, Yuan H, Schütz H, et al. GRIN2B encephalopathy: novel findings on phenotype, variant clustering, functional consequences and treatment aspects. J Med Genet. 2017;54(7):460–470.

4. Strehlow V, Heyne HO, Vlaskamp DRM, et al. GRIN2A-related disorders: genotype and functional consequence predict phenotype. Brain. 2019;142(1):80–92.

5. Benke TA, Park K, Krey I, et al. Clinical and therapeutic significance of genetic variation in the GRIN gene family encoding NMDARs. Neuropharmacology. 2021;199:108805.

6. Sadleir LG, de Valles-Ibáñez G, King C, et al. GRIN2C: a novel glutamate receptor subunit causes a broad epilepsy phenotypic spectrum. American Epilepsy Society Annual Meeting. 2018; Abstract 2.374.

7. Rubino E, Italia M, Giorgio E, et al. Exome sequencing reveals a rare damaging variant in GRIN2C in familial late-onset Alzheimer’s disease. Alzheimers Res Ther. 2025;17(1):21.

8. Wang H, Salter CG, Refai O, et al. Choline transporter mutations in severe congenital myasthenic syndrome disrupt transporter localization. Brain. 2017;140(11):2838–2850.

9. Serraz B, Grand T, Paoletti P. Altered zinc sensitivity of NMDA receptors harboring clinically-relevant mutations. Neuropharmacology. 2016;109:196–204.

10. Cheng J, Taylor KR, Nicolaisen L, et al. AlphaGenome Atlas: in silico mutagenesis of the entire human genome improves prioritization and interpretation of non-coding variants. medRxiv. Preprint posted September 2026; doi:10.64898/2026.09.16.26363192.

11. Pejaver V, Byrne AB, Feng BJ, et al. Calibration of computational tools for missense variant pathogenicity classification and ClinGen recommendations for PP3/BP4 criteria. Am J Hum Genet. 2022;109(12):2163–2177.

12. Montanucci L, Brünger T, Bhattarai N, et al. Ligand distances as key predictors of pathogenicity and function in NMDA receptors. Hum Mol Genet. 2025;34(2):128–139.

13. Kang H, Steigerwald R, Ullman EZ, et al. Mechanism of conductance control and neurosteroid binding in NMDA receptors. Nature. 2025;648(8092):220–228.

14. Chou TH, Kang H, Simorowski N, Traynelis SF, Furukawa H. Structural insights into assembly and function of GluN1-2C, GluN1-2A-2C, and GluN1-2D NMDARs. Mol Cell. 2022;82(23):4548–4563.e4.

15. Hansen KB, Wollmuth LP, Bowie D, et al. Structure, function, and pharmacology of glutamate receptor ion channels. Pharmacol Rev. 2021;73(4):298–487.

16. Siletti K, Hodge R, Mossi Albiach A, et al. Transcriptomic diversity of cell types across the adult human brain. Science. 2023;382(6667):eadd7046.

17. Swanger SA, Chen W, Wells G, et al. Mechanistic insight into NMDA receptor dysregulation by rare variants in the GluN2A and GluN2B agonist binding domains. Am J Hum Genet. 2016;99(6):1261–1280.

18. Monyer H, Burnashev N, Laurie DJ, Sakmann B, Seeburg PH. Developmental and regional expression in the rat brain and functional properties of four NMDA receptors. Neuron. 1994;12(3):529–540.

19. Gielen M, Siegler Retchless B, Mony L, Johnson JW, Paoletti P. Mechanism of differential control of NMDA receptor activity by NR2 subunits. Nature. 2009;459(7247):703–707.

20. Fry AE, Fawcett KA, Zelnik N, et al. De novo mutations in GRIN1 cause extensive bilateral polymicrogyria. Brain. 2018;141(3):698–712.

21. Xu Y, Song R, Perszyk RE, et al. De novo GRIN variants in M3 helix associated with neurological disorders control channel gating of NMDA receptor. Cell Mol Life Sci. 2024;81(1):153.

22. Ebralidze AK, Rossi DJ, Tonegawa S, Slater NT. Modification of NMDA receptor channels and synaptic transmission by targeted disruption of the NR2C gene. J Neurosci. 1996;16(16):5014–5025.

23. XiangWei W, Kannan V, Xu Y, et al. Heterogeneous clinical and functional features of GRIN2D-related developmental and epileptic encephalopathy. Brain. 2019;142(10):3009–3027.

24. Marwick KFM, Hansen KB, Skehel PA, Hardingham GE, Wyllie DJA. Functional assessment of triheteromeric NMDA receptors containing a human variant associated with epilepsy. J Physiol. 2019;597(6):1691–1704.

25. Stroebel D, Casado M, Paoletti P. Triheteromeric NMDA receptors: from structure to synaptic physiology. Curr Opin Physiol. 2018;2:1–12.

26. Karnstedt M, Perszyk RE, Myers SJ, et al. Memantine treatment in individuals with GRIN gain-of-function variants is associated with improvements in behavior, development, and seizure frequency. Epilepsia. 2026;67(4):1961–1974.

27. Swanger SA, Vance KM, Acker TM, et al. A novel negative allosteric modulator selective for GluN2C/2D-containing NMDA receptors inhibits synaptic transmission in hippocampal interneurons. ACS Chem Neurosci. 2018;9(2):306–319.

28. Dravid SM, Burger PB, Prakash A, et al. Structural determinants of D-cycloserine efficacy at the NR1/NR2C NMDA receptors. J Neurosci. 2010;30(7):2741–2754.

29. Jessen M, Frederiksen K, Yi F, et al. Identification of AICP as a GluN2C-selective N-methyl-D-aspartate receptor superagonist at the GluN1 glycine site. Mol Pharmacol. 2017;92(2):151–161.

30. Juliá-Palacios N, Olivella M, Sigatullina Bondarenko M, et al. L-serine treatment in patients with GRIN-related encephalopathy: a phase 2A, non-randomized study. Brain. 2024;147(5):1653–1666.

