## Supplementary Material (Methods S1.1-S1.7, Tables S1-S4, Figures S1-S10) for "Comparative NMDA receptor modelling links *GRIN2C* to developmental and epileptic encephalopathy"

**Preprint (medRxiv, MEDRXIV/2026/371470):** "Comparative NMDA receptor modelling links *GRIN2C* to developmental and epileptic encephalopathy"


**Authors:** Haicui Wang, Paul Atigbire, Hannele Koillinen, Teddy Grand, Anna-Kaisa Anttonen, Mikko Muona, Anna-Elina Lehesjoki, Olga Nazarova, Özkan Özdemir, Cyril Mignot, Marco Tartaglia, Cordula Knopp, Boris Keren, Enrico Bertini, Pierre Paoletti, Sebahattin Cirak*

**Corresponding author:** Univ.-Prof. Dr. med. Sebahattin Cirak, Division of Neuropaediatrics, Metabolics and Social Paediatrics, Department of Paediatrics and Adolescent Medicine, Ulm University Medical Center, Eythstr. 24, 89075 Ulm, Germany (sebahattin.cirak@uni-ulm.de)


**Preprint Privacy and Pseudonymisation Disclaimer (medRxiv Policy Compliance):** To comply with medRxiv guidelines on indirect patient identifiers, patient ages, sex, ancestry, geographical origins, and anthropometric measurements have been redacted from Section S1.1 and Supplementary Table S1. Pedigree indices, medication regimens, and detailed longitudinal clinical narratives were also omitted. Technical exome-sequencing metrics, variant annotations, and core harmonised HPO terms are retained for scientific reproducibility. Complete pseudonymised clinical case histories and full clinical tables are included in the peer-reviewed journal submission and are available to qualified researchers from the corresponding author (sebahattin.cirak@uni-ulm.de) upon reasonable request.

### Supplementary Methods

#### S1.1 Ethics approval, clinical cohorts, HPO phenotyping, and exome sequencing

Written informed consent for clinical phenotyping, genetic analysis, and publication of pseudonymised MRI and EEG was obtained from adult participants or legal guardians under the Declaration of Helsinki. Institutional review boards approved the study at the Medical Faculty, University of Cologne, approval no. 19-1269, and at the Hospital District of Helsinki and Uusimaa, approval no. HUS/2031/2020. Partner institutional approvals came from AP-HP Hôpital de la Pitié-Salpêtrière in Paris and Bambino Gesù Children's Hospital IRCCS in Rome. Patient 3 cranial MRIs were stripped of PACS identifiers, acquisition dates, and age labels before figure assembly. The four unrelated *de novo* *GRIN2C* carriers were ascertained independently through multicentre clinical exome sequencing across four centres before the five-gene comparative model was developed. All four assembled *de novo* coding variants underwent HEK293T trafficking and *Xenopus* oocyte electrophysiology prior to five-gene score generation. No score-based pre-selection or omission of *de novo* transmembrane carriers occurred.

All four *GRIN2C* variants were mapped to GRCh38 and the MANE Select reference transcript NM_000835.6 (ENST00000293190.10, 13 exons, 1,233 amino acids, UniProt Q14957). Reference databases including gnomAD v4.1, ClinVar, ChEMBL, ClinicalTrials.gov, BrainSpan, GTEx v8, Human Protein Atlas v24, AlphaGenome 2, and AlphaGenome Atlas AVI were queried through December 2026. All Human Phenotype Ontology (HPO) identifiers below were verified against the official HPO release via ontology.jax.org. Citations in square brackets ([1]–[10]) refer to the Supplementary References below, and citations labelled Main Ref. refer to the main manuscript bibliography.

**Patient 1 (c.2876G>T, p.Gly959Val, rat p.Gly952Val).** Core verified HPO terms comprise Arthrogryposis multiplex congenita HP:0002804, Skeletal muscle atrophy HP:0003202, Global developmental delay HP:0001263, and Epileptic encephalopathy HP:0200134. Neuroimaging HPO terms comprise Cerebral atrophy HP:0002059, Agenesis of corpus callosum HP:0001274, and Aqueductal stenosis HP:0002410. Age, sex, prenatal history, and detailed clinical course were redacted under medRxiv privacy guidelines. Muscle biopsy showed atrophic fibres with fibrotic degeneration and adipose replacement. Whole-exome sequencing used Agilent SureSelect Human All Exon V6 on an Illumina HiSeq 4000 with Varbank V2.25 on hg19. Mean depth reached 73×, with 96.0% of targets at ≥ 10× and 78.3% at ≥ 30×. Trio Sanger sequencing confirmed *de novo* *GRIN2C* p.Gly959Val. Additional coding variants of uncertain relevance included frameshifts in *KIF17* NM_020816.2:p.Pro991Thrfs*6, *SMPD1* NM_000543.4:p.Lys189Glnfs*4, and *FAM71E2* p.Gln500Profs*53. Missense *ARID2* p.Ile1779Asn was also noted without recorded parental segregation or population frequency. *KIF17* is not an established OMIM Mendelian disease gene, although it modulates NR2B membrane expression in rodents (Liu et al. [7]).

**Patient 2 (c.835G>A, p.Glu279Lys).** Core verified HPO terms comprise Spastic paraplegia HP:0001258, Optic atrophy HP:0000648, Sensorimotor neuropathy HP:0007141, Strabismus HP:0000486, Action tremor HP:0002345, and Postural tremor HP:0002174. Cognition was normal without seizures; age, sex, and detailed longitudinal history were redacted under medRxiv privacy guidelines. Brain MRI showed stable periventricular T2 hyperintensities without pontocerebellar hypoplasia. Proband whole-exome sequencing used Agilent SureSelect All Exon V4 at 54× mean depth with 92% at ≥ 20×, processed with BWA-MEM and GATK Best Practices on hg19. Calling yielded 78,638 high-quality variants, including 13,322 coding or splice variants and 280 rare variants at minor allele frequency below 0.1% in gnomAD. Prior targeted testing excluded *OPA1*, *MFN2*, and LHON mitochondrial variants; rare heterozygous *CDH23* and *SYCE1* variants did not match the phenotype. Trio exome sequencing confirmed *de novo* *GRIN2C* p.Glu279Lys.

**Patient 3 (c.1921G>C, p.Ala641Pro): core HPO phenotype.** Core neuroimaging HPO terms comprise Hypoplasia of the pons HP:0012110, Cerebellar hypoplasia HP:0001321, Cerebellar vermis hypoplasia HP:0001320, Subdural hemorrhage HP:0100309, and Ventriculomegaly HP:0002119. Core epilepsy and developmental HPO terms comprise Infantile spasms HP:0012469, Continuous spike and waves during slow sleep HP:0031491, Severe intellectual disability HP:0010864, and Progressive microcephaly HP:0000253. Motor and systemic features comprise Dystonia HP:0001332, Athetosis HP:0002305, Tube feeding HP:0033454, dysphagia, and nocturnal hypoventilation requiring non-invasive respiratory support. Under medRxiv privacy guidelines, individual ages, sex, ancestry, anthropometric values, medication regimens, and longitudinal narratives were redacted. Full clinical details are available from the corresponding author upon reasonable request.

**Patient 3 neuroimaging and EEG recording parameters.** Early postnatal brain MRI showed severe pontocerebellar hypoplasia, an upwardly rotated hypoplastic vermis, cystic fourth-ventricle enlargement, and bilateral frontotemporal subdural effusions without ischaemic lesions. Sleep EEG was recorded at 30 mm/s and 150 μV/cm (0.5–70 Hz), versus 200 μV/cm awake. It showed continuous spike-and-wave during slow-wave sleep with a clinical non-REM spike-wave index above 90% and marked awake attenuation. Recording ages and serial follow-up dates were redacted under medRxiv privacy guidelines.

**Patient 3 longitudinal clinical summary (redacted for medRxiv).** *Detailed longitudinal clinical status, exact milestone ages, antiseizure medication combinations, growth curves, and respiratory sleep-study metrics have been redacted from this preprint supplement to comply with medRxiv indirect-identifier guidelines. Qualified researchers may request access to the full pseudonymised clinical summary from the corresponding author (sebahattin.cirak@uni-ulm.de).*

Proband-only whole-exome sequencing for Patient 3 used Agilent SureSelect Human All Exon 50Mb V3 on an Illumina HiSeq 2000, yielding 105,059,899 reads at 97.17× mean depth with 96.5% at $\geq 5\times$ and 87.2% at $\geq 20\times$. Reads were aligned to hs37d5 and jointly called with 123 in-house comparison exomes using GATK HaplotypeCaller v3.3 at VQSR truth sensitivity 99.75%. Those 123 exomes were used for joint calling and internal frequency filtering and do not represent a multicentre case denominator. Clinical filtering reduced 40,863 high-quality variants to 12,125 coding or splice variants, 112 rare variants, zero recessive candidates, and 24 rare heterozygous candidates. Exome sequencing identified no explanatory coding variant in assessed encephalopathy or pontocerebellar hypoplasia genes, leaving *GRIN2C* p.Ala641Pro alongside maternally inherited *RNF130* p.Ile157Lys. Capillary trio Sanger sequencing confirmed *de novo* c.1921G>C, and Agena Bioscience iPLEX Pro genotyping confirmed maternity and paternity. Chromosomal microarray and genome sequencing were unavailable in the clinical record.

**Patient 4 (c.2081G>T, p.Ser694Ile).** Core verified HPO terms comprise Congenital microcephaly HP:0000252, mild Global developmental delay HP:0001263, and Autistic behaviour HP:0000729, with normal brain MRI and no epilepsy (age, sex, anthropometric measurements, and feeding history redacted per medRxiv privacy guidelines). Trio exome sequencing used NimbleGen SeqCap EZ MedExome on an Illumina NextSeq 500 (2 × 150 bp; BWA-MEM v0.7.17, GATK HaplotypeCaller v3.8, SnpEff v4.3T), filtered against gnomAD and 866 in-house exomes. BigDye Terminator v3.1 Sanger sequencing confirmed *de novo* *GRIN2C* p.Ser694Ile. Population coverage and ancestry allele counts appear in Supplementary Methods S1.3.

#### S1.2 Heterologous expression, HEK293T trafficking assays, and *Xenopus* oocyte TEVC

For HEK293T trafficking assays, rat GluN1-1a in pRcCMV and N-terminally myc-tagged rat GluN2C in pRK5 (UniProt Q00961) underwent Q5 Site-Directed Mutagenesis (New England Biolabs) with Sanger confirmation. The myc tag was inserted directly downstream of the signal peptide. Human residues Glu279, Ala641, and Ser694 share identical numbering and 100% local five-residue motif identity (ESWRL, ASYTA, RSNYR) in rat GluN2C. Human Gly959 corresponds to rat Gly952 owing to a seven-residue proline-rich indel in the intracellular C-terminal domain, with the full map in the Source Data workbook (Supplementary Table S4).

HEK293T cells were cultured in DMEM with 10% fetal bovine serum and 1% penicillin-streptomycin and co-transfected with 4 µg each of GluN1 and myc-GluN2C DNA via polyethylenimine in 10 cm dishes. After 24 hours, intact cells were labelled with Sulfo-NHS-SS-Biotin and captured on NeutrAvidin resin for surface biotinylation. Ponceau S-stained membranes were cut horizontally between 70 and 55 kDa. The 250–70 kDa upper membrane was probed sequentially with anti-myc at 1:1,000 (Miltenyi Biotec) and anti-GluN1 at 1:1,000 (Merck) across total-lysate and surface fractions. The 55–35 kDa total-lysate strip was probed with anti-actin at 1:500 (Sigma) as a loading control. Surface biotinylation provides a qualitative assay across two independent surface experiments for WT, E279K, A641P, and G952V, with S694I and total lysate in Row A. Although total-lysate GluN2C and anti-actin in Row A show slightly lower intensity for p.Ala641Pro, surface GluN2C and GluN1 signals are selectively attenuated for p.Ala641Pro across both surface membranes (Supplementary Fig. S1B–C). Supplementary Fig. S1 displays full-height cut membranes with molecular-weight markers, Ponceau S scans marking the cut line and boxed unrelated lanes labelled 'not included', and the repeat. Figure 3A preserves the original gel loading order without lane splicing, whereas oocyte plots in Fig. 3C–F and Supplementary Fig. S10 follow ascending amino-acid position.

*Xenopus laevis* oocyte harvesting and two-electrode voltage-clamp recordings followed established protocols (Mony et al. [8]; Serraz et al., Main Ref. 9) and applicable ARRIVE 2.0 reporting items. Procedures complied with EU Directive 2010/63/EU and French Law 2013-118 under institutional ethics review (CEEA-59), husbandry authorisations #C75-05-31 and #D75-05-31, and French Ministry of Research project authorisation #05137.02. Adult female *Xenopus laevis* frogs were housed in temperature-controlled aquatic tanks. Ovarian lobes were harvested surgically under tricaine methanesulfonate (MS-222) anaesthesia with postoperative recovery monitoring. Plasmids in pcDNA3 encoding untagged rat GluN1-1a and rat GluN2C underwent site-directed mutagenesis and full-length sequencing. Oocytes were co-injected with 42 nL of a 1:1 cDNA mixture at 30 ng/µL to express diheteromeric receptors containing two wild-type or two variant GluN2C subunits. Recordings were performed three days later alongside wild-type controls from the same donor frogs. Sample sizes were not pre-specified by power calculation and investigators were not blinded to construct identity. Because nuclear injection occasionally misses the nucleus, maximal current summaries include all expressing oocytes with detectable agonist-evoked current. Data were acquired with pClamp10 and analysed with KaleidaGraph 4 and SciPy at −60 mV and room temperature. External buffer contained 100 mM NaCl, 2.5 mM KCl, 0.3 mM $BaCl_2$, 5 mM HEPES, and 0.01 mM DTPA at pH 7.3.

**Maximal agonist-evoked currents.** Maximal currents elicited with 100 µM L-glutamate plus 100 µM glycine differed across constructs, with Kruskal-Wallis $H = 31.71$, $\mathrm{df} = 4$, and $P = 2.2 \times 10^{-6}$. Wild-type receptors yielded a median current of 0.70 µA across 51 oocytes with IQR 0.30–1.19 µA. All three comparators matched wild type with Bonferroni ×4 Mann-

Whitney $P = 1.00$. Median currents were 0.80 µA for p.Glu279Lys ($n = 38$, IQR 0.49–0.98), 0.70 µA for p.Ser694Ile ($n = 43$, IQR 0.28–1.03), and 0.80 µA for p.Gly959Val ($n = 31$, IQR 0.30–1.08). In contrast, p.Ala641Pro lowered median current to 0.05 µA across 25 oocytes with IQR 0.03–0.10, $U = 278$, and Bonferroni $P = 2.8 \times 10^{-4}$. In that group, 20 of 25 oocytes fell between 0.01 and 0.10 µA alongside five outliers at 0.50–0.80 µA from higher-current Series 4 and Series 7 batches.

**Glutamate concentration-response curves.** Glutamate and glycine concentration-response curves from 0.1 to 100 µM in 100 µM co-agonist were fitted to the Hill equation, $I_{\mathrm{rel}} = 1 / [1 + (\mathrm{EC}_{50} / [\mathrm{A}])^{\mathrm{nH}}]$. Fits were performed for both pooled concentration means and individual oocytes (Supplementary Fig. S10A). Per-oocyte glutamate $\mathrm{EC}_{50}$ values differed across constructs with Kruskal-Wallis $H = 28.82$, $\mathrm{df} = 4$, and $P = 8.5 \times 10^{-6}$. Pooled-curve Hill fits (± fit SE) gave 0.80 ± 0.02 µM for wild type ($n = 14$, $n_{\mathrm{H}} = 1.43$) versus 0.96 ± 0.02 µM for p.Glu279Lys ($n = 8$, $n_{\mathrm{H}} = 1.55$). For p.Glu279Lys, the pooled fit ratio was 1.20× and the per-oocyte ratio was 1.28× with Bonferroni $P = 1.1 \times 10^{-3}$. Comparators p.Ser694Ile at 0.65 ± 0.03 µM ($n = 9$, $P = 0.16$) and p.Gly959Val at 0.84 ± 0.05 µM ($n = 11$, $P = 1.00$) matched wild type. Variant p.Ala641Pro lowered glutamate $\mathrm{EC}_{50}$ 2.4- to 2.5-fold to 0.32 ± 0.01 µM across five oocytes, with $n_{\mathrm{H}} = 1.31$, $U = 0$, and Bonferroni $P = 6.9 \times 10^{-4}$.

**Glycine curves and protocol-matched controls.** Per-oocyte glycine $\mathrm{EC}_{50}$ values also differed across constructs, with Kruskal-Wallis $H = 14.38$, $\mathrm{df} = 4$, and $P = 6.2 \times 10^{-3}$. Wild type yielded 0.268 ± 0.005 µM across 12 oocytes ($n_{\mathrm{H}} = 1.29$). Comparators matched wild type with all Bonferroni $P = 1.00$: p.Glu279Lys gave 0.28 ± 0.01 µM, p.Ser694Ile gave 0.30 ± 0.01 µM, and p.Gly959Val gave 0.264 ± 0.004 µM across eight oocytes each. Variant p.Ala641Pro shifted 2.0-fold lower to 0.132 ± 0.004 µM across five oocytes, with $n_{\mathrm{H}} = 1.22$, $U = 0$, and Bonferroni $P = 1.3 \times 10^{-3}$. Datasets combined four-point protocols in Series 1–5 (0.1, 1, 10, and 100 µM) and six-point protocols in Series 7–8 adding 0.3 and 3 µM, which contained all five p.Ala641Pro cells. Protocol-matched six-point glutamate $\mathrm{EC}_{50}$ averaged 0.32 ± 0.03 µM for p.Ala641Pro versus 0.84 ± 0.06 µM for wild type ($n = 6$, $P = 0.0043$; Series 8 wild type $n = 3$, $P = 0.0357$). Glycine $\mathrm{EC}_{50}$ averaged 0.13 ± 0.01 µM versus 0.30 ± 0.05 µM for Series 7 wild type ($n = 4$, $P = 0.0159$).

**MK-801 inhibition kinetics.** Open-channel (+)-MK-801 inhibition kinetics in 100 µM L-glutamate and 100 µM glycine followed established protocols (Mony et al. [8]; Gielen et al., Main Ref. 19). Concentration was adapted to 200 nM for low-$\mathrm{P}_{\mathrm{o}}$ GluN2C, compared with 10 to 50 nM in higher-$\mathrm{P}_{\mathrm{o}}$ GluN2A and GluN2B assays. At 100 µM of each agonist, wild-type receptors sit at 125× glutamate $\mathrm{EC}_{50}$ and 373× glycine $\mathrm{EC}_{50}$, where the wild-type glutamate Hill curve reaches 99.9% of fitted maximum. Variant p.Ala641Pro sits at 312× and 758× $\mathrm{EC}_{50}$, so both constructs respond near maximally. Single-exponential decay constants $\tau_{\mathrm{off}}$

were inverted to reciprocal rates $1/\tau_{off}$ and normalised to the wild-type mean reciprocal rate, giving Kruskal-Wallis $H = 20.44$, df = 4, and $P = 4.1 \times 10^{-4}$. Wild-type $\tau_{off}$ averaged 9.97 ± 2.51 s across 19 oocytes (1.00 ± 0.25×). All three comparators matched wild type with Bonferroni $P = 1.00$. Mean $\tau_{off}$ values were 9.99 ± 1.30 s for p.Glu279Lys ($n = 8$, 0.95 ± 0.13×) and 10.81 ± 0.76 s for p.Gly959Val ($n = 8$, 0.87 ± 0.06×). Variant p.Ser694Ile averaged 9.04 ± 1.95 s ($n = 9$, 1.08 ± 0.24×; Series 3 raw $P = 0.79$). Variant p.Ala641Pro accelerated MK-801 block to $\tau_{off} = 3.40 \pm 0.47$ s across seven oocytes, yielding 2.80 ± 0.36× relative rate, $U = 133$, and Bonferroni $P = 1.2 \times 10^{-5}$. Welch $t$-tests yielded $P = 4.0 \times 10^{-10}$ on $\tau_{off}$ and $P = 1.3 \times 10^{-6}$ on normalised $1/\tau_{off}$, while alternative ratios gave 2.98 ± 0.38× (mean $\tau_{WT}/\tau_i$) and 2.93× (ratio of means).

**Recording-series stratification and blocker access.** Because Pro641 sits 3.8 Å from the modelled MK-801 vestibule pose, altered blocker access could contribute alongside the concordant agonist potency shifts indicating elevated open probability. Within recording batches, higher-current mutant oocytes in Series 4 (0.49–0.64 µA, $n = 5$) and lower-current mutant oocytes in Series 5 (0.03–0.06 µA, $n = 2$) segregated with matched wild-type amplitudes. Wild-type cells spanned 0.55–1.53 µA in Series 4 ($n = 4$) and 0.05–0.09 µA in Series 5 ($n = 2$), so amplitude and recording series cannot be separated independently. Faster block persisted within both series. Mean reciprocal rate ratios reached 2.63× in Series 4, where all five mutant cells blocked faster than all four wild-type cells. In Series 5, the ratio reached 2.99×, with both mutant cells blocking faster than both controls. An exploratory two-sided stratified exact permutation test across both series yielded $P = 0.00265$, with 2 of 756 within-series assignments matching or exceeding the observed rank-sum statistic. Against combined Series 4–5 wild-type controls (9.35 ± 1.46 s, $n = 6$ vs. 3.40 ± 0.47 s, $n = 7$), the mean $\tau_{off}$ ratio reached 2.75×. The corresponding mean reciprocal rate ratio was 2.73× (Mann-Whitney $P = 1.2 \times 10^{-3}$; Welch $P = 8.1 \times 10^{-5}$; Supplementary Fig. S10B).

**Summary of primary statistical tests.** All hypothesis tests were two-sided at $\alpha = 0.05$ unless noted. Oocyte Kruskal-Wallis tests used df = 4 ($H = 31.71$, 28.82, 14.38, and 20.44) followed by Bonferroni ×4 Mann-Whitney $U$ tests (278, 0, 0, and 133). Genomic tests yielded AVI coding $U = 13,185,841$, high-AVI domain Fisher OR = 0.700, and Epi25 DEE Fisher OR = 50.33 overall or 8.71 absent from the reference set. Position correlation gave Spearman $\rho = -0.119$ across 1,233 positions, and Zone 1 LR+ = 41.00 had a one-sided 95% Woolf lower bound of 27.49. All single-oocyte recordings with live formulas appear in the Source Data workbook (Supplementary Table S4).

#### S1.3 gnomAD v4.1 coverage profiling, AlphaGenome 2, and AVI saturation

**Exon-13 coverage and loss-of-function audit.** Exon-resolved gnomAD v4.1 evaluable allele numbers across 807,162 exomes and genomes were profiled along MANE Select *GRIN2C*

(Supplementary Table S4). Exons 2 through 12 maintained uniform median exome allele numbers of 1.31 to 1.46 million, reaching 1,461,572 in exon 9, while exon 1 in the 5′-UTR was uncaptured at AN = 1,823. In GC- and proline-rich exon 13 spanning residues 862–1,233 and harbouring p.Gly959Val, median evaluable exome allele number fell 64.5% across 1,170 variant rows to 519,315. Excluding 58 zero-AN entries raised the exon 13 median to 541,749, and combined exome-plus-genome median AN fell 61.4% to 564,518. Across the 130 transmembrane residues covering the UniProt M3 core, S1–M1, and pore segments, gnomAD v4.1 held zero missense homozygotes. Maximum allele frequency was $q = 1.13 \times 10^{-4}$, giving a Hardy-Weinberg expectation of 0.010 homozygotes across 807,162 individuals. Across MANE Select NM_000835.6, gnomAD v4.1 contained 253 canonical Variant Effect Predictor loss-of-function variants across 804 heterozygous alleles, comprising 723 exome and 81 genome alleles with zero homozygotes. These comprised 155 frameshift, 70 stop-gained, 15 splice-donor, and 13 splice-acceptor variants, with 250 mapping inside per-exon ±2 bp splice boundaries in the Source Data workbook.

**Population ancestry counts for study variants and codon 641.** Across all gnomAD v4.1 populations combined, p.Ala641Pro (17-74847388-C-G) and p.Ser694Ile (17-74846841-C-A) were absent. At codon 641, combined coverage totalled 1,612,858 alleles across all ten gnomAD ancestry groups. Counts spanned 1,179,528 non-Finnish European, 91,052 South Asian, 74,702 African/African American, 63,842 Finnish, and 59,924 Admixed American alleles. The remaining groups comprised 44,808 East Asian, 29,576 Ashkenazi Jewish, 6,082 Middle Eastern, 62,432 remaining ancestry, and 912 Amish alleles. Same-codon p.Ala641Thr (rs746610735, AC = 38, zero homozygotes) occurred in non-Finnish European individuals only: 36/1,111,574 exome and 2/67,954 genome alleles, Grpmax FAF95 = $2.40 \times 10^{-5}$, and 0/63,842 Finnish alleles. No individual clinical data are available in gnomAD to establish functional tolerance of p.Ala641Thr. Variant p.Glu279Lys (rs2037668675, zero homozygotes) appears at 6/1,307,312 exome alleles in the saturation atlas and 6/1,459,620 joint exome-plus-genome alleles in the gnomAD v4.1 browser. These six alleles comprise five non-Finnish European exome alleles (5/1,039,944; Grpmax FAF95 = $1.32 \times 10^{-6}$) and one remaining-ancestry allele (1/54,046). Variant p.Gly959Val (17-74843261-C-A, zero homozygotes) appears at 1/702,966 exome alleles in the saturation atlas and 1/854,850 joint alleles in the gnomAD v4.1 browser, occurring once in South Asian exomes (1/41,194; 0/535,626 non-Finnish European).

**AlphaGenome 2 cis-regulatory architecture.** Cis-regulatory architecture was scored across the 1 Mb transcription-start-site-centred *GRIN2C* locus on minus-strand chr17:74,842,023–74,859,885 using AlphaGenome 2 (Gayoso et al. [5]; queried December 2026). Modelling spanned 103 human bulk and single-cell conditions covering RNA-seq, ATAC, DNase, CAGE, PRO-cap, H3K4me3, H3K27ac, H3K27me3, splice junctions, sub-TAD contact maps, and 139 enhancer links across seven CNS contexts. AlphaGenome 2 predicted a bimodal CNS expression profile peaking in cerebellar granule cells at SC = 63.2 and dorsolateral prefrontal cortex astrocytes at SC = 27.2. Granule-cell signal exceeded liver at 0.3 by 213-fold and cortical glutamatergic neurons at 1.0 by 62-fold. Across adult lineages, predicted promoter H3K27ac/H3K27me3 ratios rose from 0.10 in liver and 0.49 in bulk prefrontal cortex to 2.04 in prefrontal astrocytes, 7.52 in bulk cerebellum, and 9.20 in cerebellar granule cells. Because *FDXR* terminates 2.61 kb upstream of the *GRIN2C* transcription start site, active enhancer links mapped asymmetrically downstream. Links targeted *GRIN2C* intron 1 (E1 at −4.1 kb), exon 13 (eExon PRO-cap at −16.9 kb), and *TMEM104* introns (E2–E5 from −31.8 to −51.0 kb). High-AVI gnomAD v4.1 variants were depleted inside E4 ($P = 5.3 \times 10^{-4}$), E2 ($P = 0.014$), and E5 ($P = 0.019$), with E4 remaining below 0.01 after five-enhancer correction.

**AVI saturation scoring and ascertainment-matched strata.** Dense AlphaGenome Atlas Variant Impact (AVI) saturation mutagenesis scores were retrieved from Cheng et al. (Main Ref. 10; queried December 2026). Scoring covered all 20,313 possible SNVs across the 13 exons, ±20 bp splice flanks, and 2 kb core promoter. AVI integrates 10 aggregated AlphaGenome regulatory tracks with AlphaMissense, VEP protein-termination indicators, and evolutionary conservation using gnomAD v4.1 filtering allele frequencies as genome-wide proxy training labels (Main Ref. 10). AVI Phred scores are genome-wide rank-scaled as $-10 \times \log_{10}$ of the genome-wide percentile, where Phred 20 marks the top 1% and Phred 30 marks the top 0.1%. Because gnomAD v4.1 informs global AVI training, within-gene domain comparisons at fixed AVI $\geq 20$ (M3 and S1–M1 versus peripheral domains) provide the primary regional selection test. Variant p.Ala641Pro scored 32.32, placing within the top 0.0587% genome-wide and at local rank 387 of 20,313 *GRIN2C* SNVs. Across *GRIN2C*, 4,111 SNVs appeared in gnomAD v4.1, including 1,377 at AVI $\geq 20$ and 142 at AVI $\geq 30$, with zero of 142 reaching AF $\geq 10^{-4}$. Two-sided Mann-Whitney $U$ tests evaluated selection separately within ascertainment-matched strata. Coding SNVs ($n = 11{,}097$) yielded $U = 13{,}185{,}841$, medians 21.32 versus 19.08, and $P = 1.50 \times 10^{-31}$. Splice flanks ($n = 3{,}276$) yielded $P = 1.63 \times 10^{-5}$, and the core promoter ($n = 5{,}940$) yielded $P = 0.016$.

**Allele-frequency tiers and domain depletion.** Across five gnomAD frequency tiers in the Source Data workbook, AVI medians fell from 15.33 in Singletons ($n = 1{,}963$) and 14.61 in Ultra-rare ($n = 1{,}997$) to 11.07 in Rare ($n = 103$). Low-frequency ($n = 34$) and Common ($n = 14$) tiers recorded medians of 7.33 and 10.06. Comparing observed variants at AF $< 10^{-4}$ ($n = 3{,}957$) against AF $\geq 10^{-4}$ ($n = 154$) yielded two-sided Mann-Whitney $P = 2.10 \times 10^{-8}$ (Supplementary Fig. S2C). Within coding SNVs at AVI $\geq 20$, gnomAD observation rates fell to 11.57% (14/121) in M3 and 11.61% (13/112) in S1–M1. Core LBD+TMD recorded 18.21% (465/2,553) versus 24.13% (826/3,423) in the periphery, with OR = 0.700 and $P =$

$3.73 \times 10^{-8}$. Unfiltered by AVI, 26 of 162 M3 coding SNVs (16.05%) appeared in gnomAD v4.1. Across all unfiltered coding SNVs, core LBD+TMD remained depleted at 21.0% (724/3,447) versus 26.5% (2,028/7,650; OR = 0.737, $P = 4.0 \times 10^{-10}$). This depletion persisted when omitting the CTD tail (21.0% vs. 27.9%, OR = 0.687, $P = 4.4 \times 10^{-12}$). In contrast, low-AVI (< 20) coding SNVs showed matched rates in core and periphery at 29.0% versus 28.4% (OR = 1.03, $P = 0.75$).

**M3 boundary definitions across annotation scopes.** Three M3 boundary definitions serve distinct analytical scopes. The 18-residue UniProt transmembrane M3 core (aa 627–644 within the 130-aa transmembrane span) anchors the AVI table. The 28-residue helical M3 segment (aa 627–654) anchors the zero-proline gnomAD audit, with loop allele p.Thr624Pro at AC = 2. Finally, the 34-residue extended M3 domain (aa 621–654 within the 172-aa structural TMD partition) anchors the 71.4% Zone 1 share, 70.6% polymorphism rate, and zero homozygotes (Supplementary Fig. S7E).

#### S1.4 Five-subunit saturation model, cross-subunit validation, Epi25 analysis, and evidence synthesis

We annotated all 122,645 single-amino-acid substitutions across canonical *GRIN1*, *GRIN2A*, *GRIN2B*, *GRIN2C*, and *GRIN2D* transcripts from AlphaFold DB v4 AlphaMissense tables, including 38,148 GRCh38 SNV-reachable substitutions. In *GRIN2C* across 23,427 total substitutions, 1,964 substitutions at 153 positions scored ≥ 0.952, including 461 SNV-reachable substitutions at 128 positions and 71 observed in gnomAD v4.1. Unambiguous calibration labels comprising 526 pathogenic and 1,111 benign variants were compiled across *GRIN1*, *GRIN2A*, *GRIN2B*, and *GRIN2D* from ClinVar, GRINdb, LOVD, UniProt, and 15 published cohorts. All 23,427 *GRIN2C* substitutions were excluded from training, comprising 1,798 catalogued and 21,629 unobserved entries in the Saturation Atlas Archive. Across the four reference subunits, 120 GoF and 153 LoF functionally characterised variants were compiled; excluding 16 GoF and 12 LoF variants with conflicting labels left 104 GoF and 141 LoF unambiguous out-of-fold variants for recall testing. Five standardised feature blocks entered additive $S_{\text{sum}}$, multiplicative $S_{\text{mult}}$, monotonic gradient-boosted $S_{\text{mono}}$, and ensemble models under four-fold LOGO-CV. These comprised Block A for AlphaMissense, Block B for MSA conservation and physicochemistry, Block C for coverage-corrected gnomAD v4.1 depletion excluding the queried codon, and Block E for paralogous disease transfer. Block D encoded cryo-EM 3D geometry and four conserved disulphide bridges per subunit from PDB 7EU7, 9OOS, 9OOR, 8E93, and 8E96, covering 506 of 526 pathogenic and 666 of 1,111 benign reference variants.

**Treatment of missing structural coordinates.** For residues lacking cryo-EM coordinates, we assigned fixed default distances of 30 Å to the subunit interface, 60 Å to the pore axis, and 80 Å to the N-site, M3 gate, and agonist. Missing Cα packing was set to 4.0 and gating shift to 0.0. Where tetramer relative solvent accessibility was unavailable, burial was estimated from the AlphaFold pLDDT score (defaulting to 50 when absent) as $(\text{pLDDT} - 40)/100$ clipped to 0.05–0.60.

**Fold-wise paralog feature isolation, two-stage regularisation, and out-of-fold reproducibility.** Inside each of the four LOGO-CV folds in the Reproducibility Code Archive, all four Block E paralog features were recomputed from pathogenic variants in the three training genes only. These features comprise exact-column transfer, ±3-residue window, 8-Å 3D density, and identical-substitution match, computed after excluding unaligned positions with reference index $\leq 0$, the held-out gene, and *GRIN2C*. Because Block E combines ±3-residue and 8-Å 3D density with exact-column hits, non-conserved *GRIN2C* p.Ser694Ile receives zero exact transfer yet remains in Zone 2 ($S_{\text{mult}} = 0.2474$). Model estimation proceeded in two stages: first, class-balanced L2 logistic regression with $C = 0.5$ produced standardised block predictors $\varphi_{\text{A}}$ through $\varphi_{\text{E}}$. Second, those five standardised block values and five standardised pairwise interaction products entered a class-balanced L2 logistic regression with $C = 0.3$ and intercept $-0.6824$. Primary selection chose $S_{\text{mult}}$ over $S_{\text{sum}}$, $S_{\text{mono}}$, and the ensemble because pairwise interaction terms capture joint 3D and evolutionary effects and maximised $\text{AUROC} + \text{AUPRC} - 0.5 \times \text{Brier}$. The same pooled out-of-fold predictions set Zone 1 at $\geq 0.952$ (smallest cut-off with $n \geq 50$, $\text{LR+} \geq 18.7$, $\text{PPV} \geq 0.95$) and Zone 3 at $\leq 0.148$ (largest cut-off with $n \geq 50$ and $\text{LR}{-} \leq 0.053$). Operating metrics at these cut-offs therefore represent internal cross-validation estimates. All 1,637 per-variant out-of-fold predictions appear in the Source Data workbook (Supplementary Table S4) and the Saturation Atlas Archive.

In $S_{\text{mult}}$, each raw feature is z-standardised using training-set means and standard deviations before applying intercept $-0.6824$ and the standardised model parameters in the Source Data workbook. Applying the formula to four-decimal block inputs reproduces 0.9881 for p.Ala641Pro and 0.2474 for p.Ser694Ile, while full-precision vectors match stored predictions to $< 3 \times 10^{-5}$. Uniform GRCh38 CADD v1.7 scores give 35.0 for p.Ala641Pro, 34.0 for p.Ala641Thr, 27.3 for p.Ser694Ile, 27.7 for p.Glu279Lys, and 4.3 for p.Gly959Val. In LOGO-CV, $S_{\text{mult}}$ exceeded AlphaMissense in pooled discrimination, reaching AUROC 0.9556 versus 0.9313 and AUPRC 0.9361 versus 0.8511. Brier score fell to 0.0652 versus 0.1778, and sensitivity at 5% FPR rose to 86.5% versus 65.2%. In the *GRIN2D* fold across 151 variants (14 pathogenic, 137 benign), AlphaMissense at 0.9583 slightly exceeded $S_{\text{mult}}$ at 0.9546. Against PP-dist (Montanucci et al., Main Ref. 12) on 365 unseen variants containing 287 positives, $S_{\text{sum}}$ reached AUROC 0.9507 and 86.1% at 5% FPR while $S_{\text{mult}}$ reached 0.9495 and 84.0%. Both matched PP-dist AUROC (0.9452), exceeded its 5% FPR sensitivity (73.2%), and achieved lower Brier scores in this subset (0.064 vs. 0.161). At 1% FPR, PP-dist retained an advantage at 50.9% versus 39.7% for $S_{\text{mult}}$.

**Post-hoc sensitivity analyses (structural coverage, *GRIN1* contribution, recalibrated AlphaMissense Brier, and same-codon specificity).** To assess structural scope and calibration stability on the locked out-of-fold predictions, we conducted four post-hoc sensitivity analyses:

| Post-Hoc Evaluation Stratum | Variants n (Pathogenic) | $S_{mult}$ AUROC | AlphaMissense AUROC | Δ AUROC | Scope Note |
| --- | --- | --- | --- | --- | --- |
| **All four reference genes (pooled)** | 1,637 (526) | 0.9556 | 0.9313 | +0.0243 | All 347 OOF Zone 1 entries lie at cryo-EM-resolved sites |
| **Structurally resolved (cryo-EM)** | 1,172 (506) | 0.9588 | 0.9120 | +0.0468 | 96.2% of reference pathogenic variants; 12,686/72,922 five-gene Zone 1; LR+ = 25.55, LR− = 0.0289 |
| **Unresolved coordinates** | 465 (20) | 0.6958 | 0.8472 | −0.1514 | 12/20 positives in Zone 3; LR− = 0.6224; 0/49,723 five-gene & 0/8,531 GRIN2C Zone 1 |
| **Excluding *GRIN1* test fold** | 1,297 (387) | 0.9548 | 0.9506 | +0.0042 | GRIN1 fold Δ AUROC = +0.1237; GRIN2A +0.0086; GRIN2B +0.0156; GRIN2D −0.0037 |

Refitting a one-dimensional logistic recalibration of raw AlphaMissense within each three-gene training fold yielded a pooled LOGO-OOF Brier score of 0.1105 without penalty, or 0.1121 at $C = 1.0$, versus 0.0652 for $S_{mult}$. Among 1,172 variants at structurally resolved sites (858 distinct gene-position pairs; 506 pathogenic, 666 benign), $S_{mult}$ achieved AUROC 0.9588 versus 0.9120 for AlphaMissense, with Zone 1 LR+ = 25.55 and Zone 3 LR− = 0.0289. Among 465 variants at unresolved sites (410 distinct gene-position pairs; 20 pathogenic, 445 benign), discrimination fell to 0.6958 versus 0.8472 with zero Zone 1 calls and Zone 3 LR− = 0.6224. Accordingly, $S_{mult}$ applies only to structurally resolved domains. At codon Ala641, 18 of 19 substitutions and 5 of 6 SNV-reachable substitutions scored in Zone 1. Variant p.Ala641Pro ranked 9/19 at codon 641, 36/202 among SNV-reachable M3 variants versus 46 for AlphaMissense, 45/7,204 among SNV-reachable *GRIN2C* substitutions versus 329 for AlphaMissense, and 261/23,427 overall. Excluding 212 gnomAD-only controls ($n = 1,425$, retaining 404 literature population benigns) yielded AUROC 0.9526 and Brier 0.0715. Restricting controls to ClinVar B/LB and functionally neutral alleles ($n = 1,021$: 526 pathogenic, 495 benign) yielded AUROC 0.9642 versus 0.9478 for AlphaMissense. Across 31 same-codon pathogenic/benign pairs at 21 positions in the four reference genes, both models ordered 28 pairs correctly. Removing Block E and refitting the four-block model retained pooled AUROC 0.9550, Brier 0.0660, and 85.7% sensitivity at 5% FPR. In that ablation, held-out *GRIN2C* p.Ala641Pro remained in Zone 1 at 0.9836 (rank 386/23,427), alongside p.Ser694Ile (0.2931), p.Glu279Lys (0.0434), p.Gly959Val (0.0322), and p.Ala641Thr (0.9711).

**Comparison with ACMG/AMP PP3/BP4 likelihood-ratio thresholds (established *GRIN1/2A/2B/2D*) and held-out *GRIN2C* atlas.** On the four-gene calibration pool of 526 pathogenic and 1,111 benign variants, Zone 1 ($S_{mult} \geq 0.952$; TP = 330, FP = 17; PPV =

95.1%) yields a global positive likelihood ratio of 41.00. Its approximate Wald one-sided 95% lower bound is 27.49, between Pejaver et al. (Main Ref. 11; Table 1, prior 0.0441) PP3_Moderate at 5.790 and PP3_Strong at 33.53. Zone 3 ($S_{\text{mult}} \leq 0.148$; TN = 884, FN = 22; NPV = 97.6%) yields LR− = 0.0526, with bootstrap 95% CI 0.0325–0.0756 and one-sided 95% upper bound 0.0742, between BP4_Moderate (0.1727) and BP4_Strong (0.0298). At fixed score thresholds of 0.148 and 0.952, adding the disulphide feature to the multiplicative model reduced the number of reference variants in Zone 2 from 391 to 384 of 1,637 (23.9% to 23.5%). This placed 10 of 14 pathogenic disulphides in Zone 1 and none in Zone 3 while balancing GoF (66.3%) and LoF (67.4%) recall. Applied held-out across all 23,427 *GRIN2C* substitutions (1,964 at 153 positions in Zone 1; 461 SNV-reachable at 128 positions), the atlas prioritises candidates for functional testing. Formal clinical ACMG/AMP classification requires an established gene-disease relationship from independent families for *GRIN2C*, and likelihood ratios calibrated across four constrained genes remain specific to those loci.

**Epi25 cohort comparison and *GRIN2C* variant filtering.** Across *GRIN1*, *GRIN2A*, *GRIN2B*, and *GRIN2D* in Epi25 exomes, two-sided Fisher's exact tests compared distinct case-only versus control-only substitutions in Zone 1 against Zone 3, excluding Zone 2. Across all Epi25 variants including reference overlap, DEE reached OR = 50.33 (9 Zone 1 vs. 27 Zone 3 in cases, 2 vs. 302 in controls; $P = 2.96 \times 10^{-8}$). All epilepsies combined reached OR = 9.07 (14 vs. 233 in cases, 2 vs. 302 in controls; $P = 5.18 \times 10^{-4}$). Restricting to variants absent from the reference set yielded OR = 8.71 in DEE (2 vs. 21 in cases, 2 vs. 183 in controls; exact 95% CI 0.591–123.5; $P = 0.0613$), with both case Zone 1 hits in *GRIN1*. Across all epilepsies absent from the reference set, OR was 1.03 (2 vs. 177 in cases, 2 vs. 183 in controls; $P = 1.00$; Supplementary Fig. S4). For *GRIN2C*, 544 raw Epi25 entries comprise 188 synonymous, 224 other missense, 109 damaging missense, 18 pLoF, and 5 non-coding variants. Filtering yields 333 missense rows (330 unique protein changes) and 317 canonical MANE Select substitutions with case or control allele count > 0. Among these 317 substitutions, 17 distinct Zone 1 alleles comprise four case-only (G760C, C454S, K626E, E410K) and eight control-only variants (Y643S, L810V, R516C, G817V, C458Y, Y728C, F526L, G681R). Five variants are shared (V542A, A641T, T644M, L745P, T529M), with p.Val542Ala occurring in both DEE cases and controls.

**Integrated evidence synthesis.** Supplementary Table S2 summarises the genetic, functional, structural, and developmental evidence for *GRIN2C* p.Ala641Pro. It also summarises the scope of the present findings and future translational directions.

#### S1.5 Developmental expression, RNA-modelled heterotetramer stoichiometry, and single-nucleus atlas

Developmental RNA-seq was extracted from BrainSpan across 524 samples from 42 donors covering 26 structures from 8 post-conception weeks to 40 years (Source Data workbook). In Supplementary Fig. S7, trajectories span 386 samples comprising 352 tissue samples across 11 neocortical areas and 34 cerebellar donor samples. Neocortical per-stage counts are 40, 85, 27, 30, 71, 36, and 63, while cerebellar counts are 4, 6, 3, 3, 8, 4, and 6. Prenatal cerebellar median *GRIN2C* rises from 1.30 RPKM in early fetal ($n = 4$) to 3.44 RPKM in mid fetal ($n = 6$) and 3.17 RPKM in late fetal ($n = 3$; donor values 1.12, 3.17, and 9.10 RPKM). Postnatal infancy values ($n = 3$) span 27.72, 54.77, and 67.55 RPKM, giving a 17.3-fold late-fetal to infancy median ratio and a 17.6-fold postnatal-to-prenatal ratio (48.43 vs. 2.75 RPKM); congenital pontocerebellar hypoplasia thus precedes the bulk postnatal surge. In Supplementary Fig. S8 (Part 1), the neocortical circuit panel ($n = 362$) adds four early-embryonic cortical slabs (+10 samples), totalling 396 neocortical plus cerebellar samples across seven brain circuits. RNA-modelled heterotetramer proportions shift from 43.9% late-fetal GluN1/2D/2D to 76.2% GluN1/2C/2C and 13.4% GluN1/2A/2C postnatally under random pairing of fractional *GRIN2A–GRIN2D* transcript shares, which do not directly quantify receptor protein. The binomial model restricts pairing to canonical GluN1/GluN2 tetramers because GluN3A follows distinct assembly rules, while single-nucleus *GRIN3A* co-expression in MGE interneurons appears in Supplementary Fig. S8 (Part 2). In bulk neocortex, RNA-modelled GluN1/2A/2C shares reflect mixed neuronal *GRIN2A* and astrocytic *GRIN2C* transcripts.

Adult tissue expression used GTEx v8 across 54 tissues, showing a two-region cerebellum mean of 247.8 TPM versus 23.5 TPM in cortex (ratio 10.6×; thyroid 40.0 TPM). Adult regional brain profiles across 11 regions (cerebellum 108.1 nTPM, pons 62.0 nTPM) and adult single-nucleus co-expression across 3.3 million nuclei (Siletti et al., Main Ref. 16) were extracted from Human Protein Atlas v24. Within-gene normalisation mitigated intronic gene-length capture bias (*GRIN2C* 19.8 kb vs. *GRIN2A* 430.1 kb and *GRIN2B* 544.2 kb). Multi-cluster cell-type averages in Supplementary Fig. S7C (astrocytes 152.0, cerebellar granule 116.6, upper rhombic lip 109.6, lower rhombic lip 47.4 nCPM) complement peak individual clusters in Supplementary Fig. S8 (Part 2). Forebrain pyramidal, hippocampal CA1–3, and striatal medium spiny neurons expressed minimal *GRIN2C* (0.7–0.8 nCPM). Cortical signal derived from astrocytes (292.1 nCPM in c-5, where *GRIN1* at 15.8 nCPM limits canonical tetramer assembly). Neuronal cortical expression localised to MGE GABAergic interneurons (c-32: 91.6 nCPM; hippocampus c-47: 172.3 nCPM, co-expressing *GRIN2B*, *GRIN2D*, and *GRIN3A*). Hindbrain neuronal *GRIN2C* localised to cerebellar granule cells (171.5 nCPM), upper rhombic-lip neurons (168.9 nCPM), and lower rhombic-lip pontine neurons (85.5

nCPM). These human profiles parallel rodent *Grin2c* expression studies across cerebellar granule cells, pontine nuclei, thalamus, and glia (Watanabe et al. [10]; Monyer et al., Main Ref. 18; Akazawa et al. [2]; Karavanova et al. [6]).

#### S1.6 Matched-start OpenMM relaxation and dual-template pore geometry model

Because available human GluN1/GluN2C cryo-EM structures such as PDB 8E93 (Main Ref. 14) capture closed pores, we built an open-state transmembrane scaffold from human GluN1a/GluN2B PDB 9OOR (Kang et al., Main Ref. 13; Chains A–D, residues 535–845). We remodelled Chains B and D to GluN2C via 33 transmembrane substitutions. Starting from this identical pre-relaxed scaffold, we generated matched-start WT, p.Ala641Pro (Patient 3), and same-codon population variant p.Ala641Thr (gnomAD v4.1 AC = 38) models at pH 7.4 using PDBFixer and OpenMM. Minimisations used the amber14-all force field, GBn2 implicit solvent, a 1.2 nm cut-off, 500 kJ $mol^{-1}$ $nm^{-2}$ outer scaffold Cα restraints, and unrestrained M3/M2 helices and sidechains. Post-minimisation checks verified canonical L-amino-acid Cα chirality (signed $q_{\mathrm{C}\alpha}$ = +0.71 to +0.76 under a unified right-handed convention) on all chains and native L-threonine (2*S*,3*R*) Cβ stereochemistry on both Thr641 chains (Source Data workbook). For Fig. 3B, L-glutamate and glycine coordinates were superposed from PDB 9OOR onto human GluN1a/GluN2C cryo-EM PDB 8E93 (LBD Cα RMSD 0.89–0.96 Å), placing Ser694 13.2 Å from L-glutamate.

Matched-start relaxation isolates proline amide-proton loss from threonine substitution at residue 641. Because Pro641 lacks the backbone amide hydrogen donor, the M3 N641–O637 distance increased by 1.30 Å to 4.38–4.42 Å with no backbone hydrogen bond. This change accompanied a −0.50 Å local GluN2C 641 Cα–Cα shift. Variant p.Ala641Thr preserved backbone hydrogen bonding at 3.04–3.11 Å versus 3.11–3.09 Å in wild type and shifted GluN2C 641 Cα–Cα by +0.26 Å; direct electrophysiology of p.Ala641Thr remains a priority for follow-up studies. Modelled upper-gate distances did not separate the two alleles in PDB 9OOR, as GluN2C Thr644 shifted +0.49 versus +0.44 Å, GluN1 Thr648 shifted +0.33 versus +0.58 Å, and mean M3 kink changed +0.5° versus −1.0°. Cross-template checks in GluN1/GluN2B PDB 7SAD (Chou et al. [3]) showed +0.30 Å at GluN2B Thr647 and −0.34 Å at GluN1 Thr648. The M2 QRN selectivity filter stayed intact within 0.06 Å. These implicit-solvent minimisations generate structural hypotheses regarding local M3 backbone geometry.

#### S1.7 Exploratory rigid-receptor pharmacology and six-structure redocking benchmarks

**Six-structure redocking benchmark.** We redocked six experimental NMDA receptor complexes using pocket-centred 13–18 Å boxes in AutoDock Vina v1.2.5 (20 modes, exhaustiveness 32; Eberhardt et al. [4]). Structures comprised five cryo-EM complexes (PDB 7SAD memantine, 7EU7 (*S*)-ketamine, 8E94 PYD-106, 9OOS pregnenolone sulphate, 9OOR

24(*S*)-hydroxycholesterol) and the 3.60 Å X-ray crystal structure PDB 5UN1 MK-801 (Supplementary Fig. S9A; Source Data workbook). All three open-pore blockers exceeded the 2.0 Å heavy-atom RMSD criterion across Vina, Vinardo, and flexible-sidechain OpenMM MM-GBSA, reflecting pore symmetry and omitted explicit waters. Top-1 MM-GBSA heavy-atom RMSDs reached 3.03 Å for memantine (centre-of-mass 0.42 Å), 3.62 Å for MK-801 (0.99 Å), and 4.96 Å for (*S*)-ketamine (2.49 Å), while Vina and Vinardo RMSDs spanned 3.16–6.33 Å. Only two allosteric sites met $< 2.0$ Å under Vinardo: PYD-106 at 1.81 Å (Vina 2.14 Å) and pregnenolone sulphate at 1.52 Å (Vina 1.30 Å). In the redocking benchmark table (Supplementary Table S4), minimum heavy-atom RMSDs across the MM-GBSA-rescored pose ensemble reached 3.80 Å for PYD-106 and 4.07 Å for pregnenolone sulphate. These exceed rigid Vinardo top-1 RMSDs because implicit-solvent MM-GBSA degraded lipid-exposed and interfacial poses, yielding top-1 RMSDs of 6.67 Å, 5.04 Å, and 5.29 Å.

**Five-seed paired docking (14 TMD/pore modulators vs. 8 WT-only distal modulators).** Fourteen modulators targeting the TMD pore (9 channel blockers), M1/Pre-M1/M3 collar (NAB-14 and CIQ in a recentred 18 Å cavity), and TMD sterol site (pregnenolone sulphate, 24(*S*)-hydroxycholesterol, dalzanemdor) were evaluated across matched-start WT, p.Ala641Pro, and p.Ala641Thr models. Each modulator ran over five independent random seeds with Vinardo and Vina, yielding 420 clash-free runs (Supplementary Table S3). Reported ligand-residue distances, including the 3.79 Å spacing between (+)-MK-801 and Pro641, reflect modelled docking poses. Eight distal LBD/ATD modulators (DQP-1105, QNZ46, UBP141, radiprodil, ifenprodil, PYD-106, L-serine, D-cycloserine) were docked on rigid wild-type PDB 8E93/8E94 without mutant $\Delta\Delta G$ assignment. Rigid single-seed poses show local 1.5–1.9 Å contacts for UBP141, DQP-1105, and 24(*S*)-HC.

L-Serine and D-cycloserine are listed separately in Supplementary Table S3 and the Source Data workbook. Oral L-serine is an endogenous metabolic precursor converted enzymatically by serine racemase to the GluN1 glycine-site co-agonist D-serine, evaluated clinically in *GRIN1*, *GRIN2A*, and *GRIN2B* (Juliá-Palacios et al., Main Ref. 30). In contrast, D-cycloserine acts as a GluN2C-preferring glycine-site super-agonist (Sheinin et al. [9]; Dravid et al., Main Ref. 28; alongside GluN2C-selective super-agonist AICP, Jessen et al., Main Ref. 29) binding the GluN1 glycine site directly. D-Cycloserine (ring $pK_{a1} \approx 4.4–4.5$, amine $pK_{a2} \approx 7.4$) was docked on PDB 8E93 in both pH 7.4 protonation states, giving −4.32 kcal/mol (zwitterion) and −4.18 kcal/mol (monoanion) with zero clashes. All contact residues are reported in canonical human GluN2C (Q14957) and GluN1 (Q05586) numbering. These structural profiles guide preclinical in vitro probe selection once heterozygous human GluN1/GluN2C recordings define net current direction.

### Supplementary Tables

#### Supplementary Table S1. Complete four-centre WES metrics and core harmonised HPO phenotypes (index M3 case first, aligned with Table 1). Ages, sex, ancestry, anthropometrics, medication regimens, and longitudinal clinical timelines were redacted under medRxiv privacy guidelines and are available from the corresponding author upon reasonable request.

| Parameter | Patient 3 (Index M3 Case) | Patient 4 | Patient 2 | Patient 1 |
|---|---|---|---|---|
| **Variant (GRCh38, NM_000835.6)** | chr17:74847388 C>G; c.1921G>C (p.Ala641Pro) | chr17:74846841 C>A; c.2081G>T (p.Ser694Ile) | chr17:74852176 C>T; c.835G>A (p.Glu279Lys) | chr17:74843261 C>A; c.2876G>T (p.Gly959Val) |
| **Exome capture & platform** | SureSelect All Exon 50Mb V3; HiSeq 2000 (hs37d5) | NimbleGen SeqCap EZ MedExome; NextSeq 500 (2×150 bp) | SureSelect All Exon V4; GATK hg19 | SureSelect Human All Exon V6; HiSeq 4000 (2×75 bp) |
| **Coverage metrics** | 105.1M reads; mean 97.17×; 96.5% ≥ 5×; 87.2% ≥ 20× (CMA/CNV and WGS unavailable) | Trio WES; filtered vs. gnomAD & 866 in-house exomes | Mean 54×; 92% ≥ 20× | Mean 73×; 96.0% ≥ 10×; 78.3% ≥ 30× |
| **Inheritance & parentage** | De novo by trio Sanger sequencing (parentage confirmed by Agena iPLEX Pro) | *De novo* (Trio WES + BigDye Sanger) | *De novo* (Trio WES) | *De novo* (Trio Sanger) |
| **Other coding variants noted** | *RNF130* p.Ile157Lys (maternal); 0 recessive candidates | None reported | *OPA1*/*MFN2*/LHON negative; *CDH23*/*SYCE1* non-matching | *KIF17* p.Pro991Thrfs*6 (uncertain relevance), *SMPD1*, *FAM71E2*, *ARID2* |
| **Structural brain MRI / HPO** | HP:0012110 (pons hypoplasia), HP:0001321 (cerebellar hypoplasia), HP:0001320 (vermis hypoplasia), HP:0100309 (subdural hemorrhage), HP:0002119 (ventriculomegaly) | Normal brain MRI | Stable periventricular T2 hyperintensities (no PCH) | HP:0001274 (CC agenesis), HP:0002059 (cerebral atrophy), HP:0002410 (aqueductal stenosis) |
| **Epilepsy & EEG / HPO** | HP:0012469 (infantile spasms), HP:0031491 (CSWS on sleep EEG, SWI > 90%); drug-resistant tonic seizures (ages and medication regimen redacted per medRxiv policy) | No epilepsy | No epilepsy | HP:0200134 (refractory epileptic encephalopathy) |
| **Neurodevelopment & Motor / HPO** | HP:0010864 (severe ID), HP:0000253 (progressive microcephaly), HP:0033454 (gastrostomy tube feeding, dysphagia), HP:0001332 (dystonia), HP:0002305 (athetosis), nocturnal hypoventilation (anthropometrics and longitudinal timeline redacted per medRxiv policy) | HP:0000252 (congenital microcephaly), HP:0001263 (mild delay), HP:0000729 (autistic traits) | HP:0001258 (spastic paraplegia), HP:0000648 (optic atrophy), HP:0007141 (neuropathy), HP:0002345 (tremor); normal cognition | HP:0002804 (arthrogryposis), HP:0003202 (fibrotic muscle atrophy), HP:0001263 (global developmental delay), HP:0002093 (respiratory insufficiency) |

### Supplementary Table S2. Integrated genetic, functional, structural, and genomic evidence for *GRIN2C* p.Ala641Pro

| Evidence Domain | Evidence Observed in Present Study and Literature | Scope and Future Directions |
| --- | --- | --- |
| **Genetic evidence: Case-level & segregation** | One proband with parentage-confirmed de novo M3-helix missense variant (p.Ala641Pro, absent from gnomAD v4.1; 807,162 exomes/genomes) presenting with congenital pontocerebellar hypoplasia, infantile spasms, and CSWS. Separate conference abstract reports three epilepsy families with non-M3 variants (ATD p.Asn70Lys in Zone 3 and uncalibrated CTD alleles p.Met896Thr [AC = 16] and p.Thr906Arg [AC = 2]; Sadleir et al., Main Ref. 6). | Independent recurrence in additional families will define the phenotypic spectrum of *GRIN2C* variants. |
| **Genetic evidence: Population & paralog context** | High-impact coding depletion (AVI ≥ 20) in M3 (14/121, 11.6%) and S1–M1 (13/112, 11.6%); high cross-subunit score ($S_{\text{mult}} = 0.988$; 0.9836 in Zone 1 without Block E); pathogenic paralogous M3 substitutions in *GRIN1*, *GRIN2A*, and *GRIN2B* (including single-submitter ClinVar LP *GRIN1* p.Ala645Pro). | Global GRIN2C pLoF tolerance (LOEUF = 1.01); same-codon population variant p.Ala641Thr (AC = 38) also scores 0.979; Epi25 GRIN2C Zone 1 alleles occur in both cases (4 case-only, 5 shared) and controls (8 control-only). |
| **Experimental evidence: Heterologous receptor function** | Selective reduction in HEK293T surface biotinylation pulldown (Fig. 3A, Fig. S1) and median oocyte currents (0.05 vs. 0.70 µA, n = 25 vs. 51, Bonferroni $P = 2.8 \times 10^{-4}$), accompanied by 2.0–2.5× lower agonist $EC_{50}$ (Glu 0.32 vs. 0.80 µM, $P = 6.9 \times 10^{-4}$; Gly 0.13 vs. 0.27 µM, $P = 1.3 \times 10^{-3}$; n = 5 vs. 12–14) and 2.80 ± 0.36× faster 200 nM MK-801 block (n = 7 vs. 19, $P = 1.2 \times 10^{-5}$; Supplementary Fig. S10), distinct from all three comparators. | Rat subunits containing two variant GluN2C copies in $Mg^{2+}$-free solution; future heterozygous human co-expression studies under physiological $Mg^{2+}$ can define net synaptic current direction prior to pharmacological translation. |
| **Experimental evidence: Structure & expression biology** | Matched-start OpenMM relaxation predicts selective M3 N641–O637 backbone amide-donor loss and 4.38–4.42 Å separation for p.Ala641Pro versus intact H-bonding in WT (3.11/3.09 Å) and p.Ala641Thr (3.04/3.11 Å). Adult/postnatal cerebellar enrichment of GRIN2C in BrainSpan, GTEx, and single-nucleus atlases. | Structural model uses a GluN1a/GluN2B cryo-EM template without explicit membranes; p.Ala641Thr lacks experimental electrophysiology; temporal gap between prenatal pontocerebellar hypoplasia and early- and mid-fetal cortical paucity plus postnatal cerebellar *GRIN2C* transcriptional rise (infancy n = 3). |
| **Overall evidence status** | Disruptive *de novo* M3 variant in a newly implicated NMDA receptor gene supported by convergent genetic, heterologous functional, structural, and regional selection evidence for p.Ala641Pro (formal clinical ACMG/AMP classification does not yet apply pending independent recurrence). | Future priorities: (i) independent recurrence in additional families with a matching M3 variant and phenotype to establish the full clinical spectrum, and (ii) dedicated heterozygous human co-expression studies under physiological $Mg^{2+}$ before therapeutic translation. |

### Supplementary Table S3. Exploratory five-seed paired TMD/pore docking and wild-type distal pocket summary (selected from the 22-ligand screen; 0/3 pore blockers passed < 2.0 Å redocking benchmark)

| Compound (pH 7.4 charge) | Assay Prioritisation Class | Clinical / Trial Status | CNS MPO | ChEMBL GluN2C / NMDA Potency | Paired Vinardo WT → A641P (A641T) [kcal/mol] | Vina A641P (WT) | Canonical Human Contacts (Q14957 / Q05586) |
|---|---|---|---|---|---|---|---|
| **Dextrorphan (+1)** | Open-Channel Blocker (Active Metabolite) | Active CYP2D6 metabolite | 4.22 | hNMDA $K_i$ 220 nM | −5.86 ± 0.00 → −5.69 ± 0.00 (−5.67) | −7.90 (−7.55) | 2C:N612.OD1 (2.86 Å), N1:M641.O (2.91 Å) |
| **Memantine (+1)** | Open-Channel Blocker (Probe) | Approved for Alzheimer's disease; epilepsy trial NCT03779672 | 4.38 | hGluN1/2C $IC_{50}$ 3.2 µM | −4.40 ± 0.00 → −4.23 ± 0.00 (−4.46) | −5.68 (−5.78) | 2C:N612.OD1 (2.73 Å), d(P641) = 3.74 Å |
| **Dextromethorphan (+1)** | Open-Channel Blocker (Oral Prodrug) | Approved (oral) | 4.06 | hGluN1/2C $IC_{50}$ 6.3 µM | −4.82 ± 0.00 → −5.24 ± 0.00 (−4.73) | −7.38 (−7.42) | N1:T648.OG1 (2.85 Å), d(N612) = 3.04 Å |
| **(S)-Ketamine (+1)** | Open-Channel Blocker (Probe) | Racemic trials (NCT07095842, NCT05019885); esketamine approved for TRD/MDD-SI | 4.54 | Rac. h1/2C $IC_{50}$ 4.0 µM | −4.29 ± 0.03 → −4.71 ± 0.00 (−4.55) | −6.25 (−6.04) | 2C:T644.OG1 (2.79 Å), 2C:N612.OD1 (2.96 Å) |
| **(+)-MK-801 (+1)** | Experimental Pore Blocker Reference | Non-clinical | 4.01 | h1/2C $IC_{50}$ 631 nM | −5.33 ± 0.00 → −5.54 ± 0.00 (−5.36) | −7.42 (−7.29) | Modelled pore vestibule pose (d(N612) = 3.37 Å, d(P641) = 3.79 Å) |
| **NAB-14 (0)** | GluN2C/2D-Selective NAM (Collar) | Preclinical (Swanger et al., Main Ref. 27) | 3.87 | r1/2C $IC_{50}$ 3.7 µM (>800×) | −5.33 ± 0.01 → −5.31 ± 0.02 (−5.34) | −6.70 (−6.78) | M1/Pre-M1 collar (2C:W556.NE1 3.36 Å) |
| **Dalzanemdor (0)** | GluN2C-Active Oxysterol PAM (Probe) | Discontinued post-Ph2 NMDA PAM (2024) | 2.81 | h1/2C $EC_{50}$ 79–150 nM ($E_{max}$ 86%) | −6.17 ± 0.50 → −6.36 ± 0.36 (−5.82) | −8.32 (−8.23) | TMD sterol cleft (d(N612) = 10.6 Å) |
| **Felbamate (0)** | Open-Channel Blocker (FDA BBW) | Approved (aplastic anaemia/liver BBW) | 5.01 | Poly-mechanistic AED | −4.59 ± 0.17 → −5.02 ± 0.20 (−5.06) | −6.22 (−5.83) | 2C:N612 (2.70 Å), N1:N616 (2.70 Å) |
| **PYD-106 (−1)** | GluN2C-Selective PAM Probe | Preclinical (PDB 8E94) | 3.37 | hGluN2C $EC_{50}$ 13.0 µM | WT-only distal ATD-LBD (8E94) | N/A (−7.98 WT) | 8E94 ATD-LBD (2C:Y473, 2C:S472; PAINS alert) |
| **DQP-1105 (−1)** | GluN2C/2D-Selective NAM (Low BBB) | Preclinical (Acker et al. [1]) | 2.07 | hGluN2C $IC_{50}$ 7.0 µM | WT-only distal LBD S2 (8E93) | N/A (−6.04 WT) | 8E93 LBD S2 (2C:R693, 2C:K485; 2 Ro5 viol.) |
| **Radiprodil (0)** | GluN2B-Selective Comparator (Spares 2C) | Ph3 (NCT07224581) / Ph1b (NCT07941206) *GRIN* | 4.71 | h1/2B $IC_{50}$ 4.0 nM (spares 2C) | WT-only distal ATD (8E94*) | N/A (−9.55* WT) | *Rigid ATD artefact; ChEMBL confirms GluN2B-only |
| **L-Serine (0)** | Endogenous D-Serine Precursor (Pro-Co-Agonist) | GRIN1/2A/2B Ph2A/Ph3 (Main Ref. 30; NCT07377032); no GRIN2C data | 4.42 | Metabolic precursor racemised to D-serine | WT-only distal GluN1 Gly (8E93) | N/A (−3.83 WT) | 8E93 GluN1 Gly site (acts in vivo via D-serine conversion) |
| **D-Cycloserine (0 / −1)** | Direct GluN1 Glycine-Site Co-Agonist | Approved (non-epilepsy indications) | 4.75 | h1/2C super-agonist ($E_{max}$ 150%) | WT-only distal GluN1 Gly (8E93) | N/A (−4.32 zwitt., −4.18 monoan.) | 8E93 GluN1 Gly site (N1:S756, N1:S688, N1:T518) |

Abbreviations: AED, antiepileptic drug; BBB, blood-brain barrier; BBW, FDA boxed warning; CNS MPO, central nervous system multiparameter optimisation; NAM, negative allosteric modulator; PAINS, pan-assay interference compounds; PAM, positive allosteric modulator; Ro5, Lipinski's Rule of Five; TRD, treatment-resistant depression. Open-pore blocker redocking RMSDs exceeded 2.0 Å at 3.03–4.96 Å (Supplementary Methods S1.7 and Fig. S9A). Paired five-seed TMD/pore values (mean ± SD from unrounded five-seed means) derive from matched-start OpenMM models built on PDB 9OOR. Distal LBD/ATD ligands were evaluated on wild-type human cryo-EM structures PDB 8E93/8E94 without mutant ΔΔG assignment. L-Serine acts via enzymatic racemisation to D-serine and was evaluated clinically in *GRIN1*, *GRIN2A*, and *GRIN2B* (Main Ref. 30); these structural profiles guide future in vitro pharmacological testing.

#### Supplementary Table S4. Directory of the 40-sheet Primary Source Data Workbook

| Sheet Group | Sheets Included | Contents |
| --- | --- | --- |
| **Cross-Subunit ML, OOF & Epi25 (15 sheets)** | Fam_Table1–Fam_Table8, Fam_Table11–Fam_Table17 | Gene summary (120 GoF / 153 LoF total; 104 / 141 unambiguous OOF), 4-gene LOGO-CV, unseen Montanucci et al., Main Ref. 12 benchmark, Epi25 All vs. Non-Overlapping (Zone 1 vs. Zone 3 Fisher tables), uniform CADD v1.7 (GRCh38), $S_{\text{mult}}$ standardisation check, score-zone partitions, Epi25 544-to-317 variant filtering, 17-allele *GRIN2C* Zone 1 Epi25 list, and Fam_Table17_LOGO_OOF_1637 (all 1,637 per-variant OOF predictions) |
| **AlphaGenome 2 & AVI (6 sheets)** | AG2_Table1, AG2_Table2, AG2_Table6, AG2_Table9, AG2_Table10, AG2_Table13 | gnomAD v4.1 constraint, exon-13 coverage drop (aa 862–1,233), 103-condition expression/chromatin table, 20,313-SNV AVI five-tier allele-frequency and domain tables, enhancers E1–E5 |
| **Expression & RNA-Modelled Tetramer Atlas (8 sheets)** | Exp_E1–Exp_E4, Tet_O1–Tet_O4 | Five-gene polymorphism comparison, domain-stratified homozygotes (M3_Gate 34 aa + TMD_Other 138 aa = 172 aa), BrainSpan developmental trajectories (n = 352 neocortical + 34 cerebellar = 386 in E3; n = 362 + 34 = 396 incl. 4 embryonic slabs in O1; 524 total), GTEx v8 13 brain regions, HPA v24 11 regions and 3.3-million single-nucleus RNA-modelled tetramer atlas |
| **Matched-Start OpenMM & Exploratory Docking (7 sheets)** | Drg_D1–Drg_D6 (incl. Drg_D2_5Seed_Paired_TMD & Drg_D2b_All54_Docking_Cat) | 22-ligand CNS MPO/ChEMBL catalogue (L-serine vs. D-cycloserine separated; pH 7.4 D-cycloserine 0 / −1), six-structure experimental (5 cryo-EM + 5UN1 3.60 Å X-ray) Vina/Vinardo/MM-GBSA benchmarks (0/3 pore blockers < 2.0 Å), 420-run 5-seed paired docking, matched-start OpenMM WT/A641P/A641T geometry table, clinical trials catalogue, and human/rat residue conversion map |
| ***Xenopus* Oocyte Electrophysiology (4 sheets)** | Ooc_1_MaxCurrents_DNA, Ooc_2_DR_Glu, Ooc_3_DR_Gly, Ooc_4_MK801_200nM | Complete single-oocyte TEVC datasets (maximal currents n = 25–51/construct; L-glutamate and glycine concentration-response recordings n = 5–14 with live normalisation formulas and per-oocyte Hill $EC_{50}$ fits; 200 nM MK-801 decay constants $\tau_{\text{off}}$, peak currents, batch series, and live WT-normalised rate formulas n = 7–19) |
| **Companion Archives** | Saturation Atlas and Reproducibility Code Archives (deposited on Zenodo and GitHub upon publication; available on request) | Five-subunit 122,645-substitution Parquet atlas, complete 23,427-substitution *GRIN2C* CSV pathogenicity map, and fourteen portable modelling/export scripts with standalone OOF verification (verify_oof_metrics.py) |

#### Supplementary Figure Legends

- **Supplementary Fig. S1.** Original full-height horizontally cut HEK293T immunoblot membranes and corresponding Ponceau S scans span 250 to 35 kDa. Blots retain the original gel loading order without lane splicing (WT, E279K, A641P, G952V = human p.Gly959Val, S694I), whereas oocyte plots in Fig. 3C–F and Supplementary Fig. S10 follow ascending amino-acid order. Row A displays the total-lysate Ponceau S scan cut horizontally between 70 and 55 kDa alongside full cut-membrane anti-myc, anti-GluN1 (250–70 kDa), and anti-actin (55–35 kDa) blots. Row B shows the primary surface biotinylation Ponceau S scan, with boxed 'not included' lanes marking unrelated constructs omitted from this study, beside full cut-membrane anti-myc and anti-GluN1 blots. Row C presents an independent four-construct surface repeat covering WT, E279K, A641P, and G952V without S694I, paired with its Ponceau S scan and cut-membrane blots.
- **Supplementary Fig. S2.** AlphaGenome 2 cis-regulatory specificity spans 103 human conditions, with promoter H3K27ac/H3K27me3 ratios rising from 0.10 in liver to 9.20 in cerebellar granule cells. Panel B maps downstream enhancers E1–E5 in intron 1 and

*TMEM104* plus the exon-13 eExon. Lower panels show ascertainment-stratified 20,313-SNV AVI selection and allele-frequency depletion comparing observed variants at $AF < 10^{-4}$ ($n = 3{,}957$) against $AF \geq 10^{-4}$ ($n = 154$; Mann-Whitney $P = 2.10 \times 10^{-8}$). Five-tier AVI medians are 15.33, 14.61, 11.07, 7.33, and 10.06 in the Source Data workbook, and p.Ala641Pro ranks in the top 0.0587% genome-wide and 387/20,313 locally. Right panels display unfiltered all-coding-SNV gnomAD observation rates (M3 26/162 = 16.05%) and ultra-high AVI ≥ 30 (top 0.1%) domain densities.

- **Supplementary Fig. S3.** Four-gene leave-one-gene-out cross-validation benchmarks $S_{\text{mult}}$ across *GRIN1*, *GRIN2A*, *GRIN2B*, and *GRIN2D* covering 526 pathogenic and 1,111 benign reference variants (Source Data workbook). Per-gene AUROCs include the *GRIN2D* fold ($n = 151$: 14 pathogenic, 137 benign), where AlphaMissense at 0.958 slightly exceeds $S_{\text{mult}}$ at 0.955. On 365 unseen variants against PP-dist (Montanucci et al., Main Ref. 12), $S_{\text{sum}}$ (86.1%) and $S_{\text{mult}}$ (84.0%) exceed PP-dist (73.2%) at 5% FPR. Both models also achieve lower Brier error in this subset (0.064 vs. 0.161), while PP-dist retains an advantage at 1% FPR (50.9% vs. 39.7%). Panel D shows five-block feature weights and fold stability in the additive model $S_{\text{sum}}$.

- **Supplementary Fig. S4.** Likelihood-ratio three-zone score partition spans the four established reference genes *GRIN1*, *GRIN2A*, *GRIN2B*, and *GRIN2D*. Zone 1 (≥ 0.952) yields point LR+ = 41.0 with a one-sided 95% lower bound of 27.5, between Pejaver et al. (Main Ref. 11) PP3_Moderate (5.790) and PP3_Strong (33.53). Zone 3 (≤ 0.148) yields LR− = 0.0526 with bootstrap 95% CI 0.0325–0.0756, between BP4_Moderate (0.1727) and BP4_Strong (0.0298). Across unambiguous functionally characterised variants, Zone 1 achieves balanced gain-of-function (66.3%, $n = 104$) and loss-of-function (67.4%, $n = 141$) sensitivity. In Panel C, bars plot Zone 1 shares over all variants (Z1 / total), while Fisher's exact odds ratios compare Zone 1 against Zone 3 excluding Zone 2. Across all Epi25 variants, DEE gave OR = 50.33 (9 Zone 1 vs. 27 Zone 3 in cases; 2 vs. 302 in controls; $P = 2.96 \times 10^{-8}$). All epilepsies combined gave OR = 9.07 (14 vs. 233 in cases; 2 vs. 302 in controls; $P = 5.18 \times 10^{-4}$). Restricting to variants absent from the reference set gave OR = 8.71 in DEE (2 vs. 21 in cases; 2 vs. 183 in controls; 95% CI 0.591–123.5, $P = 0.0613$). Across all non-overlapping epilepsies, OR was 1.03 (2 vs. 177 in cases; 2 vs. 183 in controls; $P = 1.00$). Panel D summarises the five-subunit 122,645-substitution score partition containing 12,686 Zone 1 calls.

- **Supplementary Fig. S5.** Cross-paralog LBD-TMD structural high-score alignment spans *GRIN2B* reference columns 406–840 alongside cryo-EM 3D proximity to functional sites. Cryo-EM coordinates resolve 506 of 526 pathogenic and 666 of 1,111 benign reference variants. Unresolved residues are excluded from Panels B–C and receive fixed 30, 60, and 80 Å defaults plus pLDDT-based burial during modelling (Supplementary Methods S1.4). Lower panels display heterotetramer burial distributions and standardised $S_{\text{mult}}$ main and pairwise multiplicative model parameters.

- **Supplementary Fig. S6.** Full-length held-out *GRIN2C* 23,427-substitution saturation score map spans 1,233 residues, assigning 1,964 Zone 1 substitutions across 153 positions (461 SNV-reachable across 128 positions; 71 observed in gnomAD v4.1). Panel B displays domain-stratified score-zone proportions (Zone 1 $\geq 0.952$, Zone 2, Zone 3 $\leq 0.148$), peaking in extended M3 at 71.4%, S1–M1 at 63.7%, M4 at 36.8%, and S2–M4 at 29.8%. Panel C compares position-level $S_{\text{mult}}$ against gnomAD v4.1 total missense allele count (Spearman $\rho = -0.119$, $P = 2.79 \times 10^{-5}$, $n = 1{,}233$; 105/153 or 68.6% of Zone 1 positions carry rare alleles). Panel D shows the transmembrane residues 539–667 heatmap.

- **Supplementary Fig. S7.** Five-gene developmental expression in BrainSpan covers 352 neocortical tissue samples from 11 areas and 34 cerebellar donor samples, with per-stage counts on x-axes. Panel A overlays the six individual late-fetal and infancy cerebellar donor values ($n = 3$ each). Companion panels compare gnomAD v4.1 gene constraint (LOEUF vs. missense o/e) and GTEx v8 cerebellar-to-cortical enrichment (10.6× for *GRIN2C*). Panel E shows domain-stratified polymorphism tolerance across the 34-aa extended M3 segment (70.6% polymorphic) and 138-aa other TMD segments (172-aa structural vs. 130-aa AVI partition), confirming zero *GRIN2C* M3/TMD homozygotes and zero helical M3 prolines across residues 627–654.

- **Supplementary Fig. S8 (Parts 1 and 2).** RNA-modelled developmental, adult regional, and single-nucleus human NMDA receptor heterotetramer atlas is presented across two plates for print legibility. Part 1 (Panels A–C) shows the equal-pairing RNA stoichiometry model, including binomial shares such as 76.2% in postnatal cerebellum, across four BrainSpan circuits and 11 adult HPA v24 regions. Developmental circuits span 362 neocortical samples including four early-embryonic slabs alongside 34 cerebellar/URL, 29 thalamic, and 32 hippocampal samples. Part 2 (Panels D–E) maps single-nucleus co-expression across 3.3 million adult brain nuclei alongside modelled heterozygous tetramer burden. Forebrain pyramidal neurons express minimal *GRIN2C* (0.7–0.8 nCPM), whereas expression concentrates in cerebellar granule cells, pontine neurons, MGE interneurons (c-32/c-47 co-expressing *GRIN3A*), and astrocytes where low *GRIN1* (15.8 nCPM) limits canonical tetramer assembly.

- **Supplementary Fig. S9.** Exploratory physics-based pharmacology and redocking benchmarks evaluate six experimental NMDA receptor complexes comprising five cryo-EM structures and 3.60 Å X-ray crystal structure PDB 5UN1 MK-801. Across Vina, Vinardo, and MM-GBSA, zero of three open-pore blockers passed the $< 2.0$ Å RMSD criterion (memantine 3.03 Å, MK-801 3.62 Å, (*S*)-ketamine 4.96 Å), whereas two of three allosteric sites passed under Vinardo. Panel B displays matched-start M3 kink and chirality checks alongside dual-template pore shifts (9OOR GluN2C vs. 7SAD GluN2B). Panel C plots five-seed paired −Vinardo docking scores in score units across 14 TMD/pore modulators, and Panel D presents modelled 3D binding poses on p.Ala641Pro as testable structural hypotheses.

- **Supplementary Fig. S10.** Single-oocyte *Xenopus* TEVC agonist $EC_{50}$ distributions and 200 nM (+)-MK-801 amplitude and recording-series quality control are plotted in ascending amino-acid order (WT, E279K, A641P, S694I, G952V = human p.Gly959Val). Panel A shows per-oocyte Hill-fitted $EC_{50}$ values for L-glutamate (filled, $n$ = 5–14) and glycine (open hatched, $n$ = 5–12). Variant p.Ala641Pro reduces glutamate $EC_{50}$ 2.4-fold (Bonferroni $P = 6.9 \times 10^{-4}$) and glycine $EC_{50}$ 2.0-fold ($P = 1.3 \times 10^{-3}$), while p.Glu279Lys shows a minor 1.28-fold upward glutamate shift ($P = 1.1 \times 10^{-3}$). Panel B plots individual oocyte MK-801 decay constants $\tau_{off}$ against peak current across Series 4 and Series 5 separately. Mutant p.Ala641Pro maintains accelerated block at 3.40 ± 0.47 s (n = 7) in both Series 4 (2.63×, n = 5 vs. 4) and Series 5 (2.99×, n = 2 vs. 2). An exact stratified test across both series yields P = 2.65 × 10−3. Against combined Series 4–5 wild-type controls (9.35 ± 1.46 s, $n$ = 6), the mean $\tau_{off}$ ratio is 2.75× and the mean rate ratio is 2.73× (Mann-Whitney $P = 1.2 \times 10^{-3}$, Welch $P = 8.1 \times 10^{-5}$).

### Supplementary Figure S1. Original Cut-Membrane HEK293T Western Blots, Ponceau S Scans, Anti-Actin & Repeat

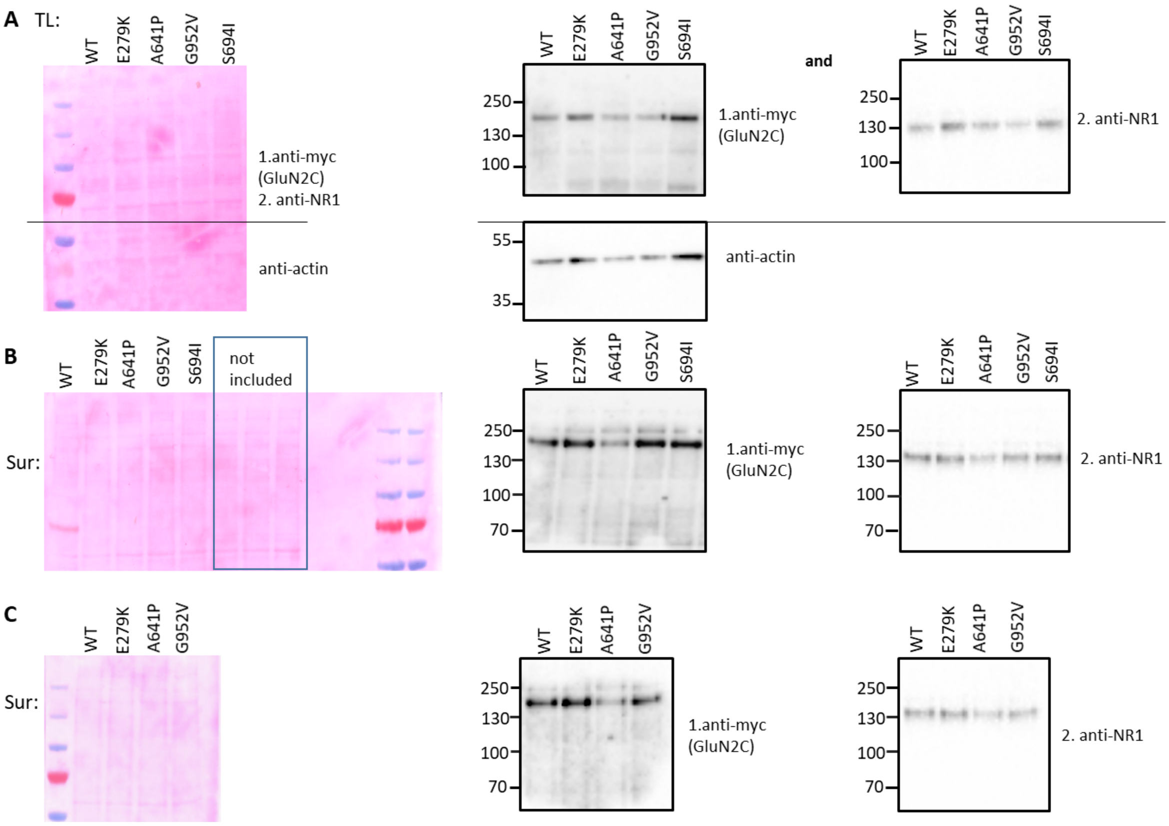

### Supplementary Figure S2. AlphaGenome 2 Cis-Regulatory Specificity, Cross-Tissue H3K27ac/H3K27me3 Ratio & AVI

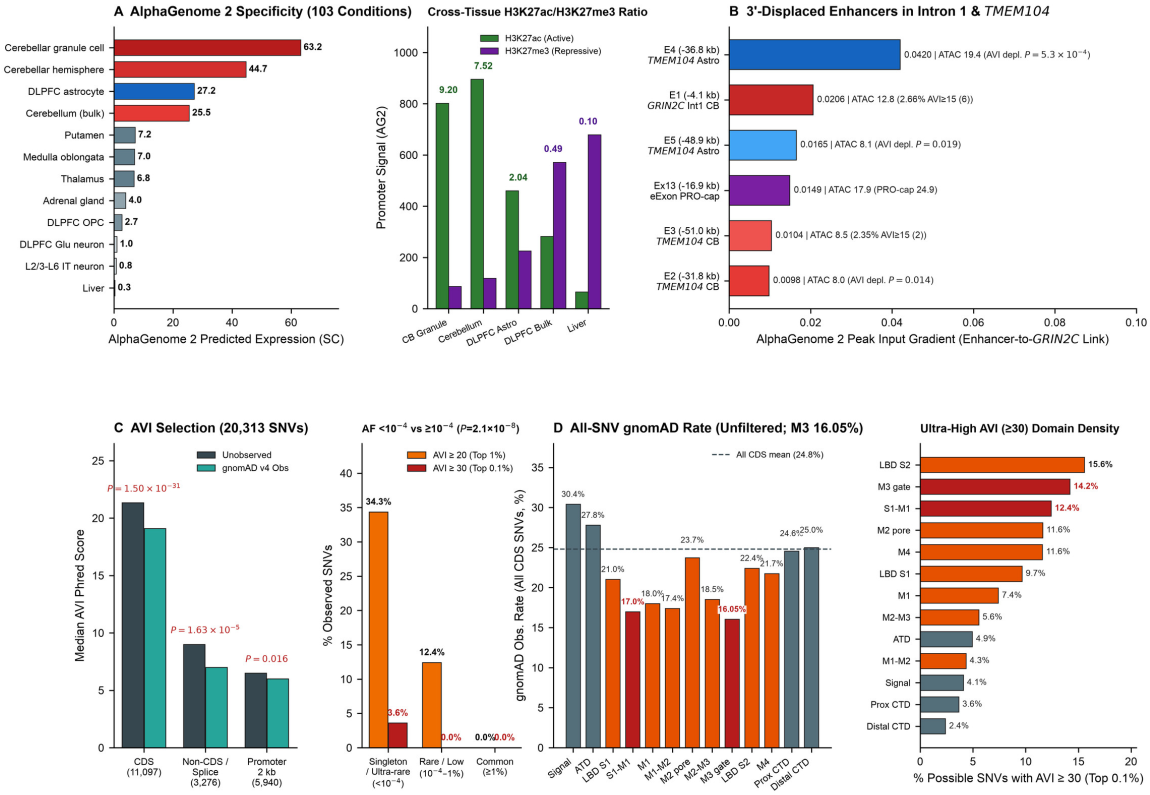

### Supplementary Figure S3. Four-Gene LOGO-CV Benchmark & Unseen PP-dist Sensitivity

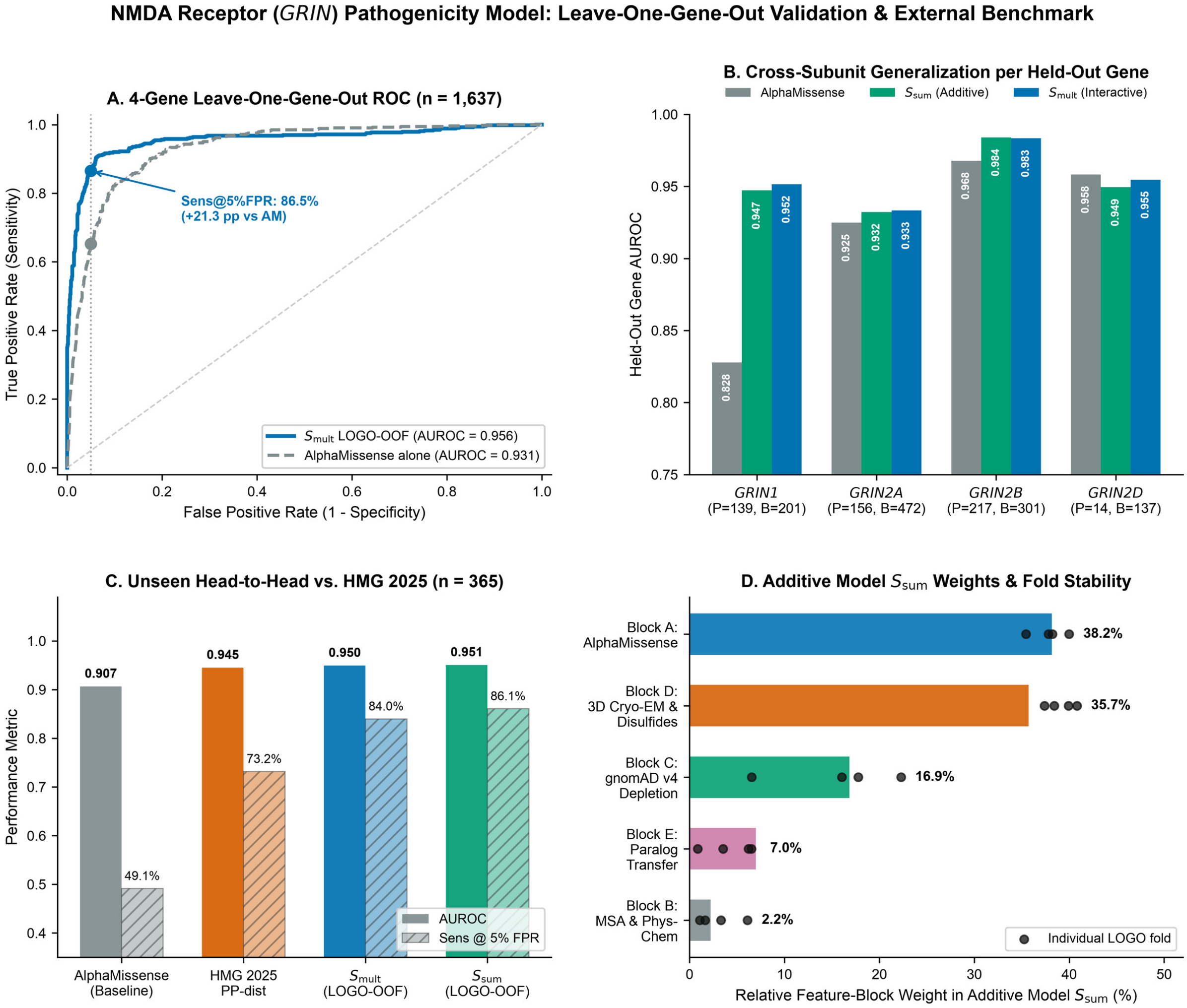

### Supplementary Figure S4. Three-Zone Score Partition (*GRIN1/2A/2B/2D*), GoF/LoF Recall & Epi25 Zone 1 Shares

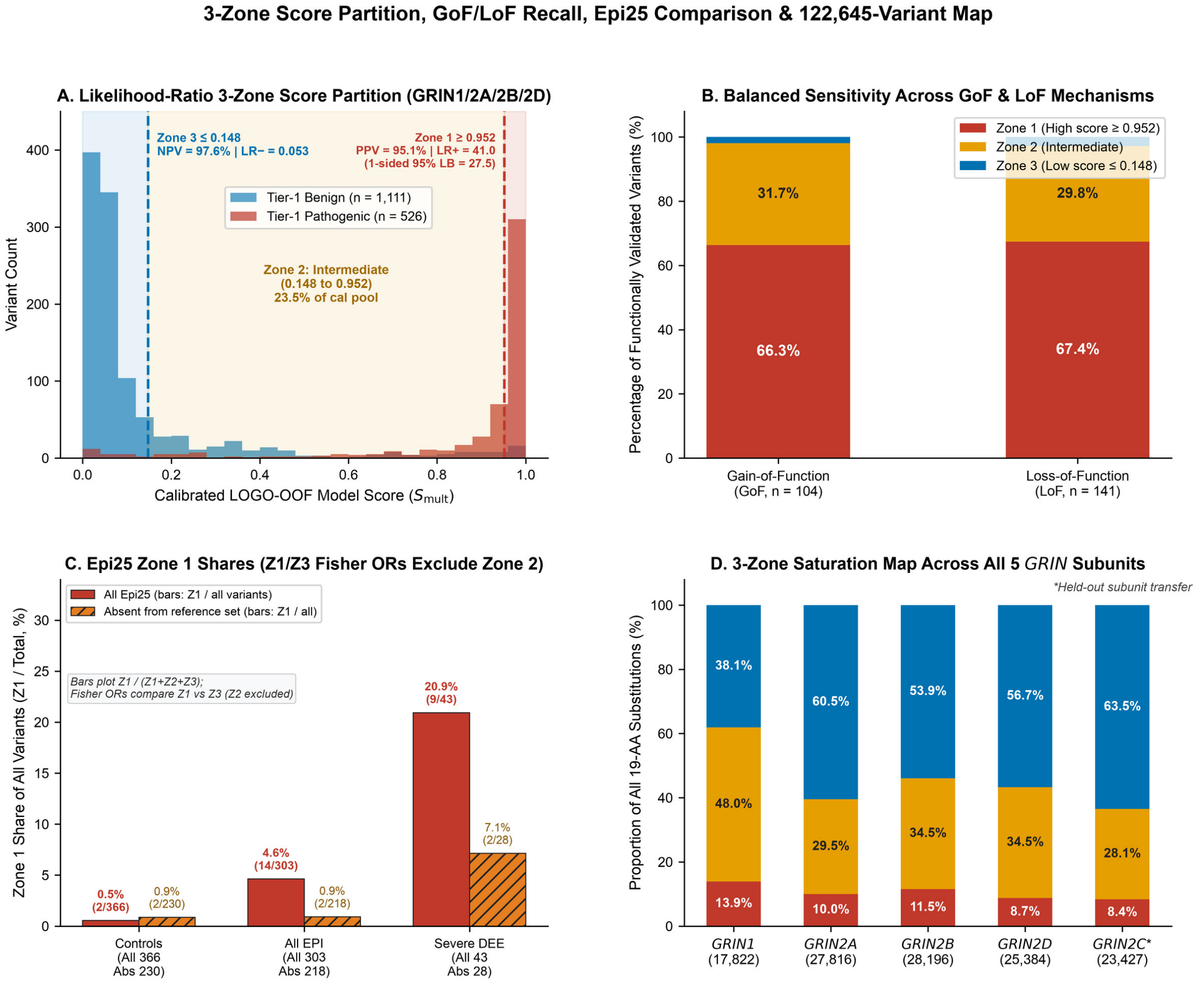

### Supplementary Figure S5. Cross-Paralog Cryo-EM Alignment (506/526 P & 666/1,111 B Resolved) & Standardised Model Parameters

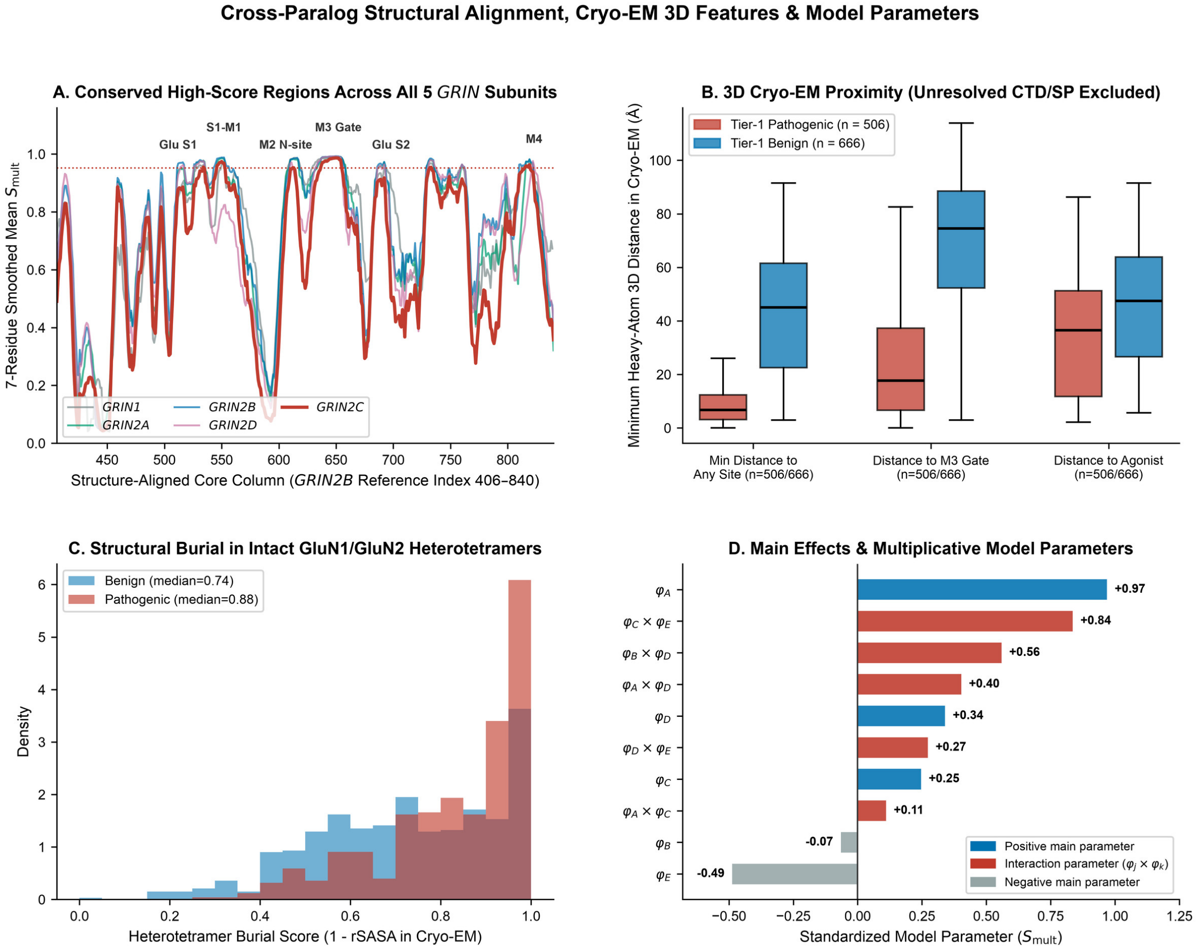

### Supplementary Figure S6. Full-Length Held-Out *GRIN2C* 23,427-Substitution Saturation Score Map

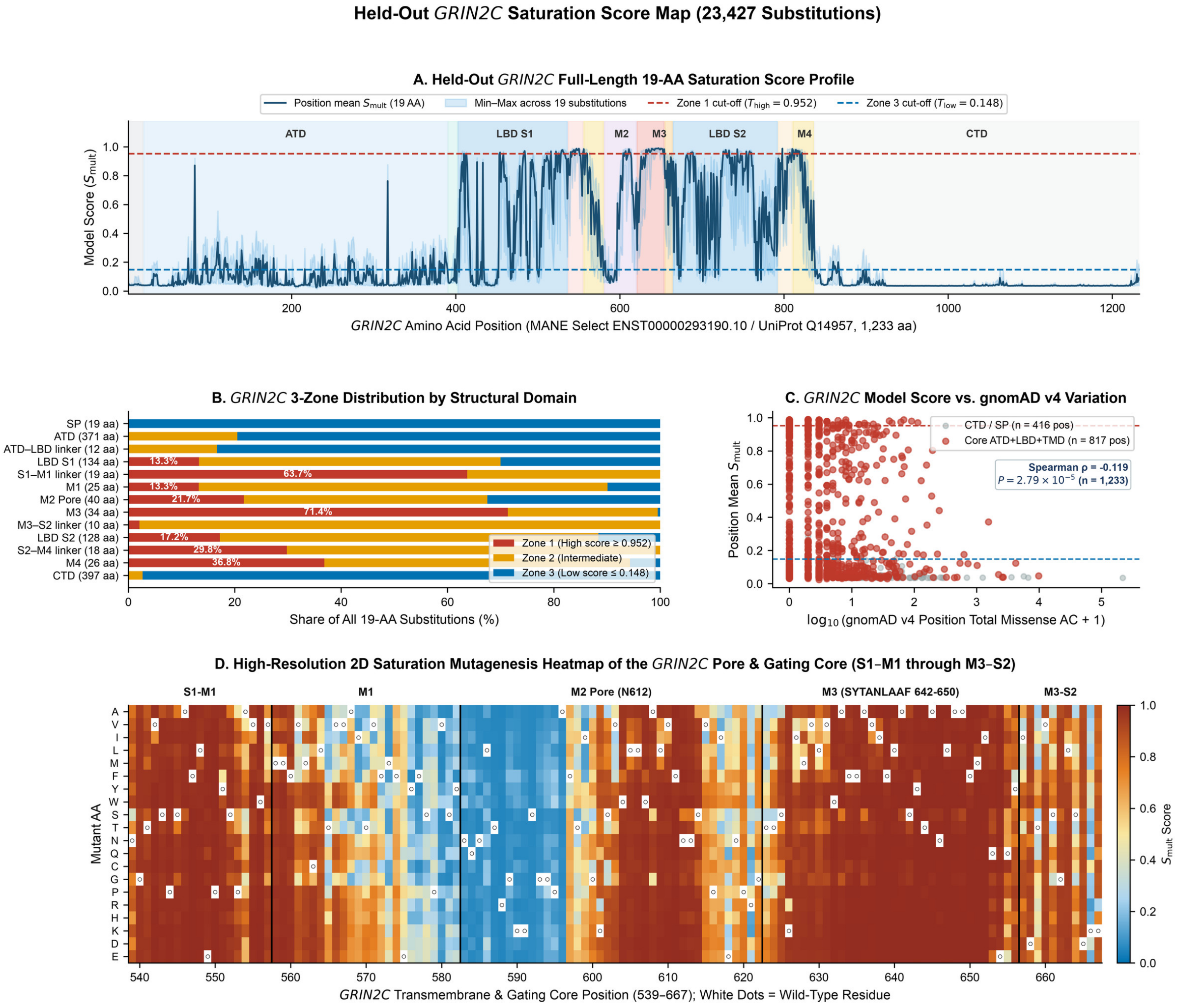

### Supplementary Figure S7. Five-Gene Developmental Expression (n = 352 + 34), Constraint & Domain Polymorphism

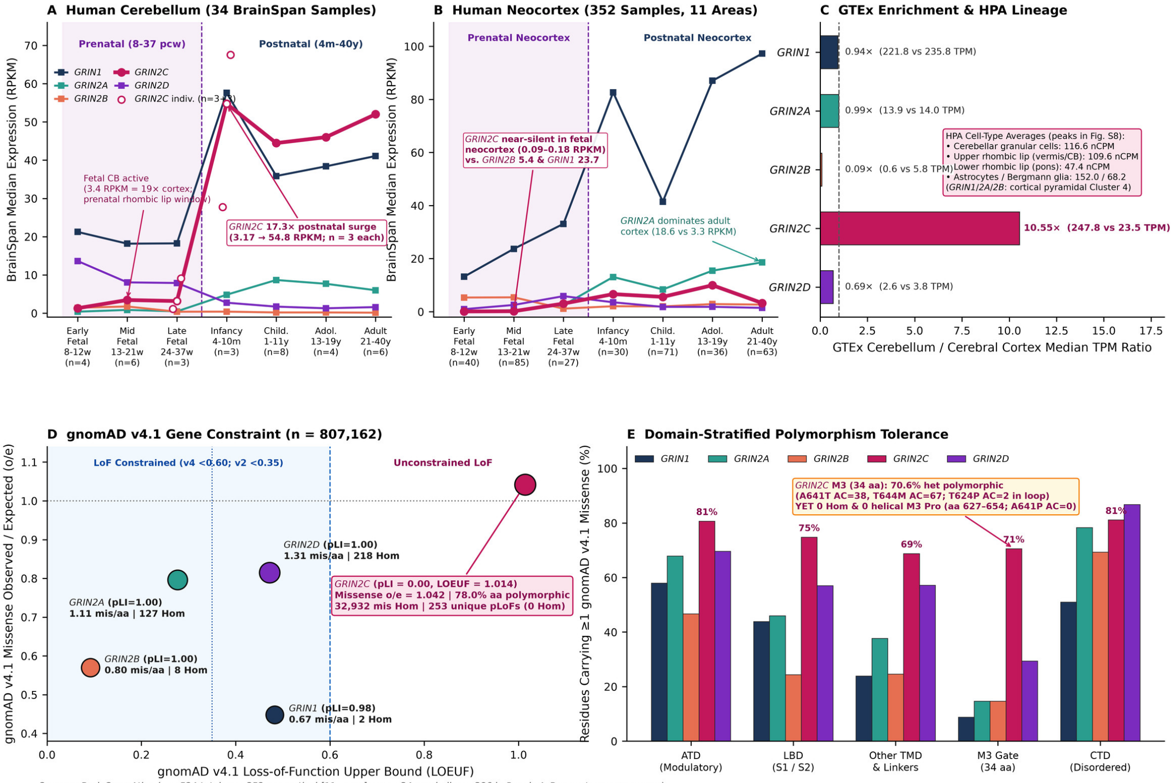


*Sources: BrainSpan Atlas (n = 524 total; n = 352 neocortical [11 areas] + n = 34 cerebellar = 386 in Panels A–B; per-stage n on x-axes), GTEx v8 (2-region CB/cortex means; 54 tissues), HPA v24 single-nucleus brain atlas (adult), and gnomAD v4.1 (807,162 exomes/genomes).*

### Supplementary Figure S8 (Part 1: Panels A–C). RNA-Modelled Developmental & Adult Regional NMDA Heterotetramer Atlas

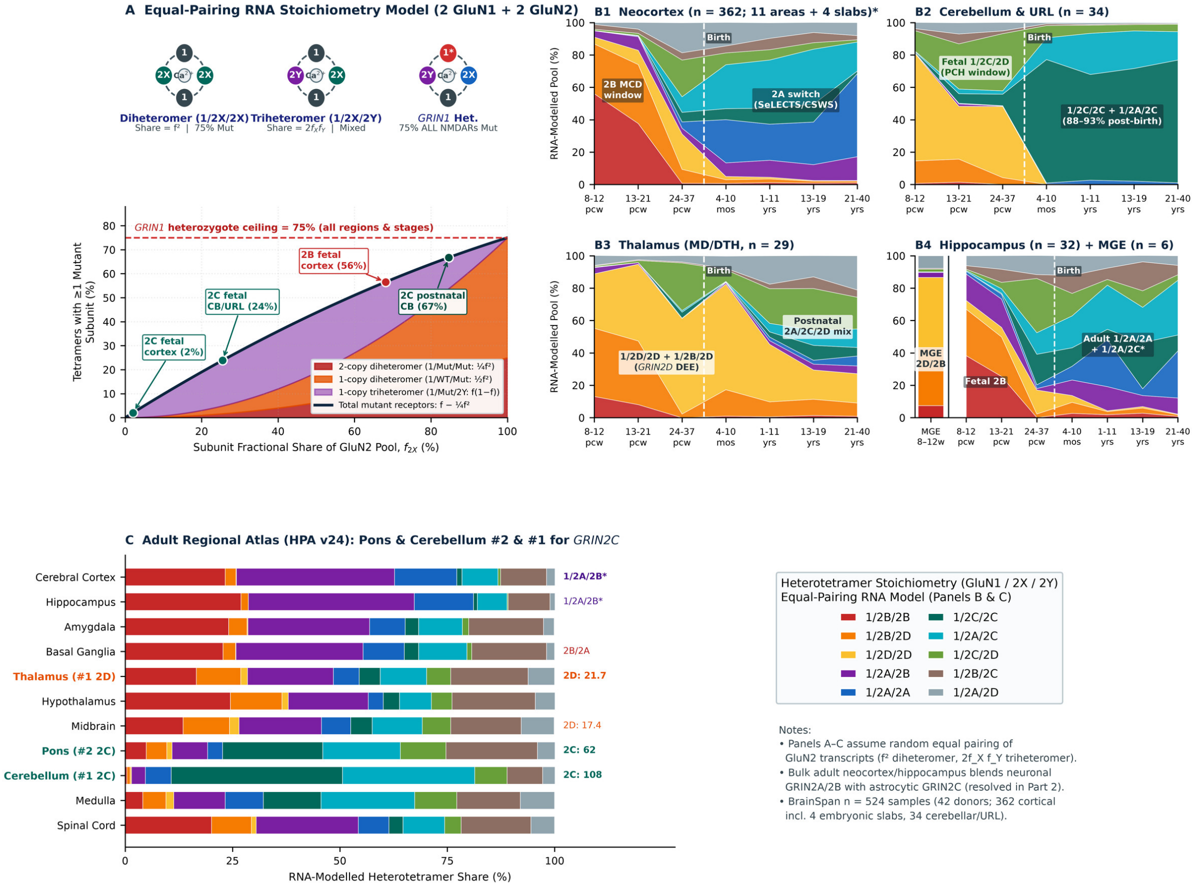

### Supplementary Figure S8 (Part 2: Panels D–E). Single-Nucleus Co-Expression (3.3M Nuclei) & Modelled Heterozygous Tetramer Burden

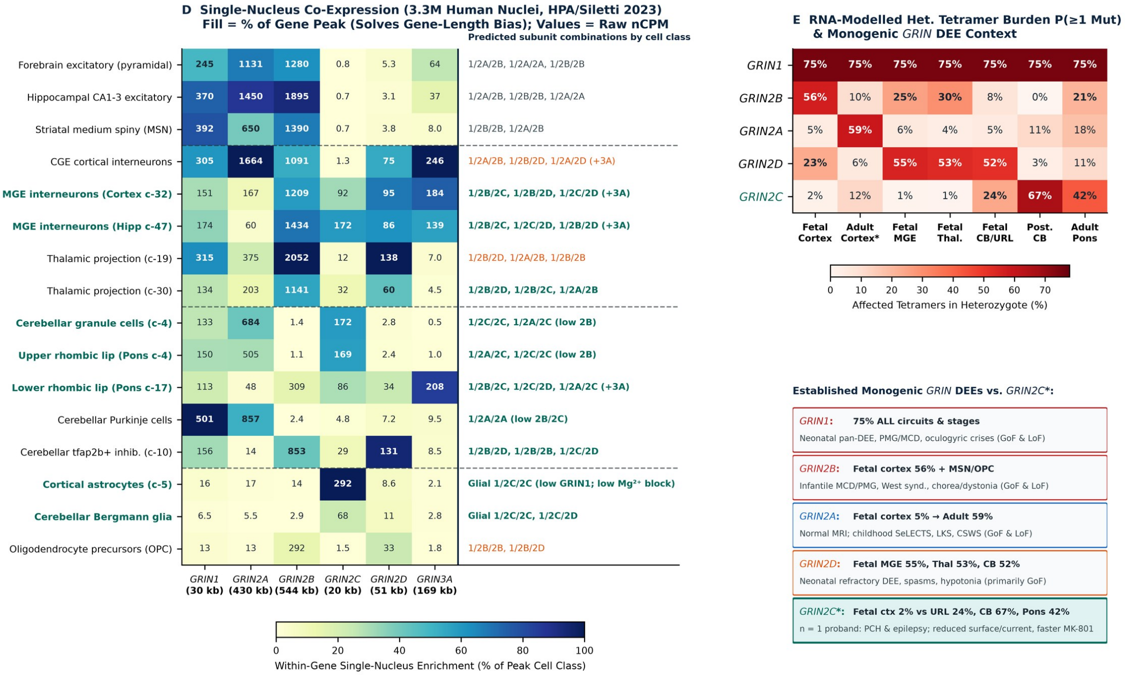


* Bulk adult neocortex/hippocampus blends neuronal *GRIN2A/2B* with astrocytic *GRIN2C* (292 nCPM; capped by astrocytic *GRIN1* 15.8 nCPM); adult single-nucleus data (Panel D) show cortical pyramidal neurons express 0.7–0.8 nCPM *GRIN2C*, whereas *GRIN2C* concentrates in cerebellar granule cells, upper/lower rhombic lip, discrete MGE interneurons (c-32/47; *GRIN3A* co-expressed), and glia. **GRIN2C*: n = 1 functional proband (p.Ala641Pro).

### Supplementary Figure S9. Exploratory Physics-Based Benchmarks (0/3 Pore Blockers < 2.0 Å), OpenMM & 5-Seed Docking

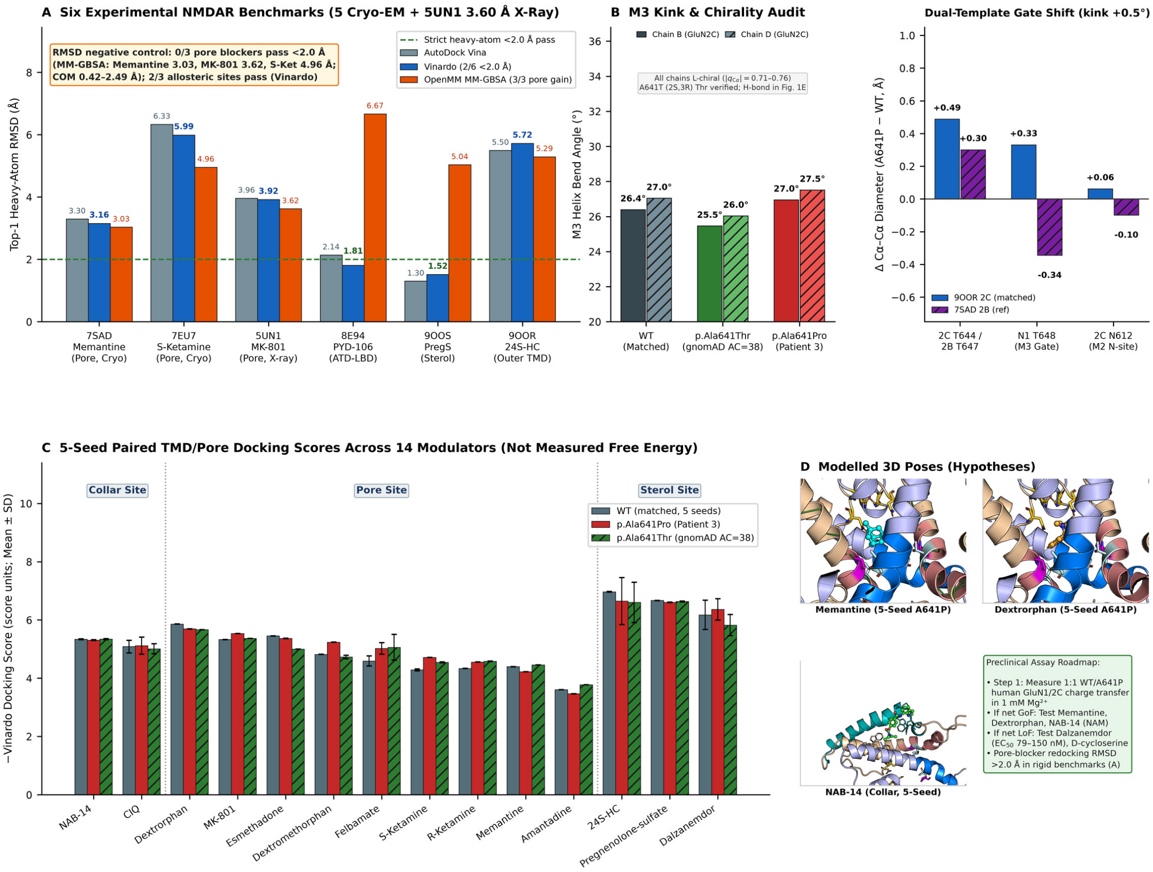

### Supplementary Figure S10. Per-Oocyte Agonist EC50 Distributions and MK-801 Amplitude/Batch Quality Control

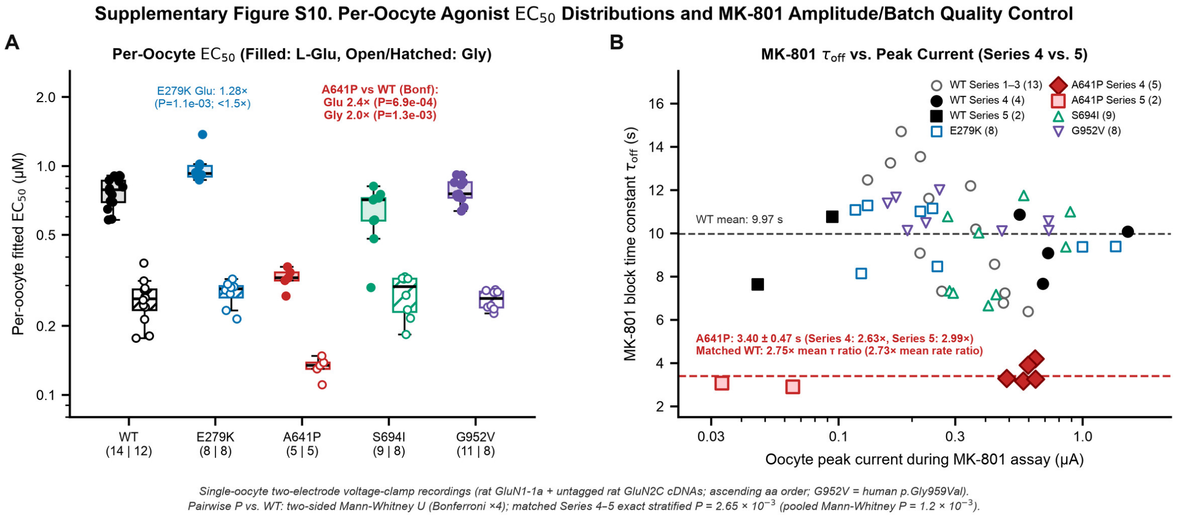


### Supplementary References


1. Acker TM, Yuan H, Hansen KB, et al. Mechanism for noncompetitive inhibition by novel GluN2C/D N-methyl-D-aspartate receptor subunit-selective modulators. Mol Pharmacol. 2011;80(5):782–795. doi:10.1124/mol.111.073239

2. Akazawa C, Shigemoto R, Bessho Y, et al. Differential expression of five N-methyl-D-aspartate receptor subunit mRNAs in the cerebellum of developing and adult rats. J Comp Neurol. 1994;347(1):150–160. doi:10.1002/cne.903470112

3. Chou TH, Epstein M, Michalski K, et al. Structural insights into binding of therapeutic channel blockers in NMDA receptors. Nat Struct Mol Biol. 2022;29(6):507–518. doi:10.1038/s41594-022-00772-0

4. Eberhardt J, Santos-Martins D, Tillack AF, et al. AutoDock Vina 1.2.0: New docking methods, expanded force field, and Python bindings. J Chem Inf Model. 2021;61(8):3891–3898. doi:10.1021/acs.jcim.1c00203

5. Gayoso A, Mottram A, Karollus A, et al. AlphaGenome 2. bioRxiv. Preprint posted November 2026; doi:10.64898/2026.11.11.765857

6. Karavanova I, Vasudevan K, Cheng J, et al. Novel regional and developmental NMDA receptor expression patterns uncovered in NR2C subunit-beta-galactosidase knock-in mice. Mol Cell Neurosci. 2007;34(3):468–480. doi:10.1016/j.mcn.2006.12.001

7. Liu Y, Tian X, Ke P, et al. KIF17 modulates epileptic seizures and membrane expression of the NMDA receptor subunit NR2B. Neurosci Bull. 2022;38(8):841–856. doi:10.1007/s12264-022-00888-9

8. Mony L, Zhu S, Carvalho S, et al. Molecular basis of positive allosteric modulation of GluN2B NMDA receptors by polyamines. EMBO J. 2011;30(15):3134–3146. doi:10.1038/emboj.2011.203

9. Sheinin A, Shavit S, Benveniste M. Subunit specificity and mechanism of action of NMDA partial agonist D-cycloserine. Neuropharmacology. 2001;41(2):151–158. doi:10.1016/S0028-3908(01)00073-9

10. Watanabe M, Inoue Y, Sakimura K, et al. Developmental changes in distribution of NMDA receptor channel subunit mRNAs. Neuroreport. 1992;3(12):1138–1140. doi:10.1097/00001756-199212000-00027
